# CHCHD10 upregulation drives motor neuron degeneration in SOD1-ALS through a shared disease pathway

**DOI:** 10.64898/2026.12.29.26371689

**Authors:** JoonHyung Park, Jiaxing Wang, Nicolas Delestrée, Anand Goswami, John G. Pagiazitis, Karen Ling, Chloé Southiphong, Iliana A. Goula, Paymaan Jafar-nejad, Vilas Menon, Neil A. Shneider, George Z. Mentis

**Author notes:** correspondence: George Z. Mentis.

## Abstract

Amyotrophic lateral sclerosis (ALS) is a progressive and ultimately fatal neurodegenerative disorder characterized primarily by the degeneration of spinal motor neurons. Most cases of ALS have no known genetic cause, but a small fraction is associated with a pathogenic variant in a growing list of genes. Despite growing understanding of disease mechanisms in ALS, few effective therapies are available. ALS-associated genes are functionally diverse but can be grouped into distinct functional classes, raising the question of how these seemingly unrelated proteins interact functionally within shared pathways of neurodegeneration. To explore early molecular mechanisms in SOD1-ALS, we performed an unbiased transcriptional analysis of vulnerable motor neurons from SOD1-G93A mice at the earliest behavioral manifestation of disease, prior to motor neuron loss. This approach revealed a robust upregulation of Chchd10, a mitochondrial protein that has been genetically implicated in ALS, whose pathogenic variants destabilize mitochondrial bioenergetics. Here, we investigated the involvement of Chchd10 upregulation in disease mechanisms by integrating, motor unit physiology, transcriptomic analysis, assessment of human SOD1 postmortem tissues, along with *in vivo* normalization of Chchd10 in SOD1 mice utilizing an antisense oligonucleotide (ASO) and mouse genetics. We show that ASO-mediated knockdown of Chchd10 rescues vulnerable motor units in the SOD1-G93A mice and preserves neuromuscular junctions, leading to significant behavioral improvement. Consistent with the role of Chchd10 in mutant SOD1-mediated neurodegeneration, genetic elimination of the protein extends survival in SOD1 mice. Our results indicate that upregulation of Chchd10 contributes to motor unit degeneration and motor dysfunction in SOD1-ALS, and demonstrate a functional interaction between Chchd10 and SOD1 and a convergent pathogenic mechanism between two seemingly disparate genetic forms of ALS.

## INTRODUCTION

Amyotrophic lateral sclerosis (ALS) is a neurodegenerative disease in which progressive loss of motor function leads to paralysis and death (Masrori & Van Damme, 2020; Moens et al., 2025). ALS is closely associated with frontotemporal dementia (FTD) and shares clinical, pathological, and genetic links that define a broad ALS-FTD disease spectrum. Approximately 10-15% of ALS cases are caused by a pathogenic variant in a growing list of genes that encode proteins involved in diverse cellular processes including RNA metabolism, axonal transport, proteostasis, and mitochondrial structure and function (Goutman et al., 2022; Masrori & Van Damme, 2020). This genetic heterogeneity reflects the diversity of mechanisms underlying ALS/FTD but also suggests convergent pathways leading to the selective degeneration of motor neurons in ALS and to the possibility of a general therapeutic strategy across ALS/FTD subtypes. The great majority of ALS cases, both sporadic and familial (fALS), share a common pathological signature of hyperphosphorylated, ubiquitinated, and cytoplasmically mislocalized TDP-43, found in the spinal cord and brain of approximately 95% of patients (Arai et al., 2006; Neumann et al., 2006). This unifying proteinopathy is notably absent however, in ALS caused by mutations in *SOD1*, whereas inclusions are instead immunoreactive for mutant SOD1 and immunonegative for TDP-43 (Mackenzie et al., 2007; Tan et al., 2007) – a distinction shared, as an additional outlier, by ALS caused by mutations in *FUS* (Mackenzie et al., 2010). We recently extended this TDP-43-negative classification to ALS caused by mutations in *CHCHD10*, providing a comprehensive neuropathological and biochemical characterization of a large CHCHD10-R15L pedigree that establishes the absence of TDP-43 pathology in this subtype (Kwan et al., 2026). Together, SOD1- and CHCHD10-associated ALS thus define a distinct, TDP-43-negative disease class, raising the possibility of a shared pathogenic mechanism distinct from that driving the large majority of ALS/FTD cases.

Variants in the gene encoding *SOD1* (Cu/Zn superoxide dismutase 1) are responsible for ∼20% of fALS cases (Huang et al., 2024; Monteiro Neto et al., 2025; Rosen et al., 1993). Over the last 30 years, the SOD1-G93A transgenic mouse model (Gurney et al., 1994), has been used to explore key mechanisms of SOD1-mediated ALS (Ziser et al., 2025). Although the toxic gain of function of mutant SOD1 is well established, the downstream molecular events that initiate dysfunction and loss of vulnerable motor units remain incompletely defined. To address this, we undertook an unbiased transcriptional analysis of vulnerable spinal cord motor neurons from SOD1-G93A mice at the onset of behavioral manifestations of disease, prior to any significant motor neuron loss.

Several studies have reported on transcriptional changes from motor neurons in ALS using mouse models, including SOD1-G93A mice (Ferraiuolo et al., 2007; Mei et al., 2025; Sun et al., 2015). However, despite the identification of several genes dysregulated in ALS, differentiating between pathogenic and adaptive responses has proven difficult. Transcriptional changes that lead to the functional loss of motor units have not been established, likely due to broad gene changes measured across all motor neurons, including both vulnerable and resistant subpopulations. Our experimental approach revealed a robust upregulation of Chchd10 (coiled-coil-helix-coiled-coil-helix domain-containing protein 10) in vulnerable motor neurons in SOD1-G93A mice. Chchd10 is a mitochondrial protein enriched at cristae junctions that interfaces with the MICOS complex (Bannwarth et al., 2014; Zhou et al., 2019) and is involved in oxidative phosphorylation (Genin et al., 2016; Straub et al., 2018). Intriguingly, genetic variants in *CHCHD10* are associated with a spectrum of neuromuscular and neurodegenerative disorders including ALS and FTD (Bannwarth et al., 2014; Genin et al., 2016; Kwan et al., 2026). Our discovery of early Chchd10 upregulation prompted us to investigate the functional role of Chchd10 in SOD1-mediated ALS.

Here, we charted the temporal dynamics of Chchd10 expression in SOD1-G93A male mice, tested its impact on motor-neuron survival, and evaluated whether Chchd10 contributes causally to early motor unit dysfunction and disease progression. We identified postnatal day 50 (P50) as the onset of disease in male SOD1-G93A mice. Integrating motor unit physiology, motor neuron–specific transcriptomics, human postmortem analyses, and *in vivo* ASO perturbation of Chchd10, we uncovered a mitochondria-centered mechanism whereby mutant SOD1-dependent Chchd10 upregulation produced a toxic gain of function that undermined motor-unit integrity outside the canonical TDP-43 axis. In SOD1-G93A mice in which Chchd10 levels are elevated in motor neurons, treatment with an antisense oligonucleotide (ASO) targeting Chchd10 resulted in the rescue of vulnerable motor units coupled with significant behavioral improvement. Consistent with the role of Chchd10 in the pathogenesis of SOD1-ALS, we found that Chchd10 upregulation was also evident in the spinal cord and cerebral cortex from postmortem SOD1-ALS patients. Together, these findings identify mutant SOD1-dependent Chchd10 upregulation as an early driver of motor unit degeneration and suggest a potential therapeutic strategy by which lowering Chchd10 levels could complement the direct targeting of SOD1 itself. Moreover, because *CHCHD10* variants alone cause ALS, these findings raise the question of whether Chchd10 plays a more prominent role in the pathogenesis of ALS.

## RESULTS

### An early disease onset determined by walking activity in SOD1-G93A mice

One of the earliest symptoms in patients with ALS is the progressive loss of voluntary muscle contraction (Masrori & Van Damme, 2020). We therefore aimed to define the onset of disease using a behavioral assay, that measures the daily distance traveled in freely moving mice, as a proxy for voluntary muscle contraction and impaired movement as observed in ALS patients. We focused our investigation in male SOD1-G93A mice, since they exhibit ALS phenotype earlier and to a greater extent compared to female counterparts (Suzuki et al., 2007; Veldink et al., 2003). We utilized a running wheel system (Scurry Trac; see Methods) on individually caged mice (Bennett et al., 2014) and found that ALS mice travelled shorter distances as early as one month old (38% reduction) (Fig. 1A). The daily distance traveled by mutant mice increased progressively, though at a lower rate compared with healthy controls. These observations indicate that the onset of disease in SOD1-G93A, with respect to the voluntary walking distance assay, occurs as early as ∼P40. This result suggests that dysfunction of motor units might be central to the behavioral deficits observed.

**Figure 1.**
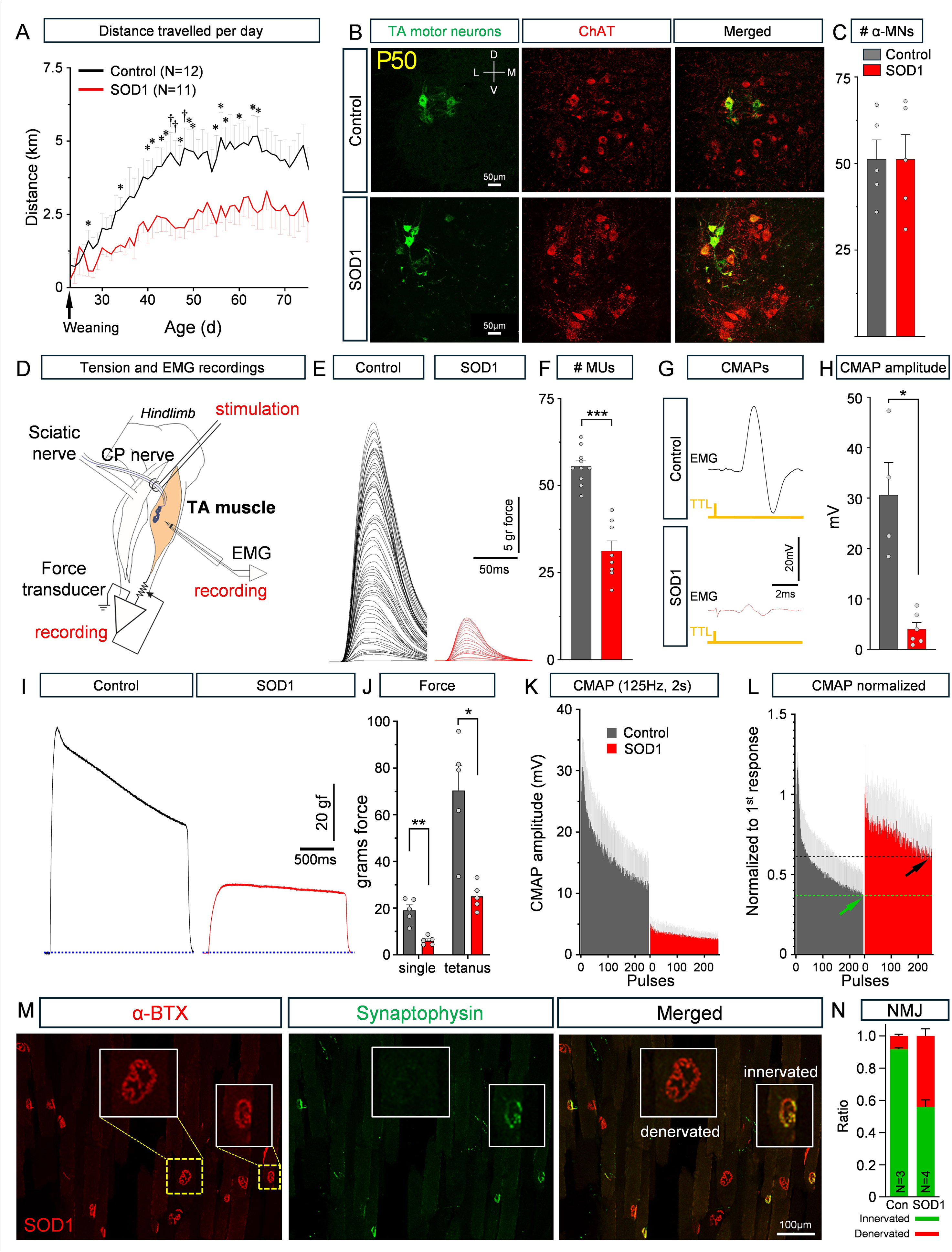
SOD1-G93A male mice exhibit deficits in walking due significant loss of TA motor units at P50. (**A**) Longitudinal investigation of the distance traveled per day per mouse, quantified using the Scurry Trac system in control (black, N=12) and SOD1-G93A (red, N=11) male mice. SEM is shown only in one direction for clarity. t-test with Welch’s correction at each age: * p<0.05, † p<0.01. (**B**) Z-stack projection of confocal images showing ChAT immunoreactivity (red) and labelled TA motor neurons with CTb-488 (green) from a control and SOD1-G93A male mouse at P50. D: dorsal, V: ventral, M: medial, L: lateral. (**C**) The average number of TA α-motor neurons in control (black, N=5) and mutant (red, N=5) male mice at P50. No significant difference, p=0.99, t-test. (**D**) Diagram illustrating the experimental protocol for *in vivo* tension and EMG recordings from the TA muscle following stimulation of the common peroneal (CP) nerve. The tendon of the TA muscle was mounted on a force transducer to measure the force produced by the TA muscle. A bipolar electrode inserted in the belly of the muscle was used to record EMG activity. All other surrounding muscles were denervated. (**E**) Superimposed tension recordings from the TA muscle following incremental stimulation intensities of the CP nerve, in a control (black) and a mutant (red) mouse at P50. (**F**) The average number of functional motor units in control (black, N=10) and mutant (red, N=8) mice at P50. *** p<0.001, t-test. (**G**) CMAP recordings from the TA muscle following supramaximal intensity stimulation (yellow) of the CP nerve in a control (black) and a mutant (red) mouse at P50. (**H**) CMAP amplitude in control (black, N=4) and mutant (red, N=6) mice at P50. * p=0.011, t-test. (**I**) Fused tetanic tension recordings from the TA muscle following supramaximal stimulation of the CP nerve at 125Hz (for 2secs) in a control (black) and a mutant (red) mouse at P50. (**J**) Maximum force in a single twitch and tetanic (125Hz, 2sec) stimulation, in control (black, N=5) and mutant (red, N=5) mice at P50. * p=0.033, *** p=0.008, t-test. (**K**) Change of CMAP amplitude following continuous stimulation of the CP nerve at 125Hz for 2 seconds in control (black, N=5) and mutant (red, N=5) mice at P50. Grey area denotes SEM. (**L**) Change of normalized (to the first response) CMAP amplitude to illustrate the difference in the rate of decay in CMAP response in control (black) and mutant (red) mice. Green (in control) and black (in SOD1) dotted lines and arrows indicate the lowest value. (**M**) Z-stack projection of confocal images showing immunoreactivity for synaptophysin (green) and α-BTX (red) marking NMJ synapses in the TA muscle in a mutant mouse at P50. Dotted boxes in yellow shows at higher magnification (insets) examples of a denervated and an innervated NMJ. (**N**) Quantification of TA NMJ innervation in control (N=3) and mutant mice (N=4) at P50. All graphs show mean ± SEM.

### Loss of functional motor units marks the onset of disease

To identify changes that may contribute to the reduction in distance travelled by SOD1 mutants, we focused on the motor units of mice at P30 and P50, ages at which behavioral differences became apparent. Our goal was to determine the earliest age at which the reduction in distance travelled by SOD1 mice was due to motor unit dysfunction. To address this, we investigated the motor units in the tibialis anterior (TA) muscle, an essential muscle required for walking and vulnerable in ALS (Bączyk et al., 2021; Hegedus et al., 2007; Kaplan et al., 2014; Pun et al., 2006).

We first investigated whether there is a loss of any TA motor neurons at these ages. To identify TA motor neurons, we retrogradely labeled their soma by injecting the fluorescent neurotracer Cholera Toxin β-subunit conjugated to Alexa 488 (CTb-488) into the TA muscle *in vivo* (Suppl. Fig. 1A, for experimental timeline). The lumbar spinal segments L3-6 mice were collected, sectioned with a Vibratome and immunolabelled with ChAT antibody, an established marker of motor neurons (Fig. 1B). To separate α- from γ-motor neurons, we verified the presence of ChAT+ C-boutons (see Methods) and performed analysis of the L4-L5 motor neuron soma size distribution at P50. We concluded that motor neurons larger than 340 μm^2^ could be considered as α-motor neurons (Suppl. Fig. 1B), in agreement with previous studies (Friese et al., 2009; Shneider et al., 2009). Our analysis revealed that the total number of TA α-motor neurons did not differ between SOD1 mutants and their control counterparts at either P50 (Fig.1B,C) or P30 (Suppl. Fig. 1C,D), indicating that there is no loss of TA motor neurons at these disease stages. Thus, death of motor neurons cannot account for the decline in motor function observed at this age.

We next investigated whether the number of functional motor units are altered in ALS mice. To do so, we conducted force transduction measurements from the TA muscle isometrically, following stimulation of the common peroneal (CP) nerve in anesthetized mice (Fig. 1D). The progressive increase in stimulation intensity of the CP nerve allowed an incremental recruitment of individual motor units and resulted in a stepwise increase of the TA evoked force (Fig. 1E). In this manner, we were able to count the entire set of functional TA motor units. Remarkably, we found a significant ∼40% reduction in the number of TA motor units between SOD1 and control mice at P50 (Fig. 1E,F) but not at P30 (Suppl. Fig. 1F,G). Importantly, there was a close association between the number of α-motor neurons (Suppl. Fig. 1D) and the number of functional motor units (Suppl. Fig.1G) in both genotypes, validating the accuracy of the functional motor unit enumeration, at an age where there were no changes between SOD1 and control mice. This observation suggests that motor units’ dysfunction might be responsible for the behavioral deficit at ∼P50.

Next, we tested whether continuous high frequency (125Hz) activation of motor units -emulating fused tetanic contraction -could uncover any differences in muscle contraction in ALS mice. We compared the TA maximal tetanic force as well as the amplitude of the compound muscle action potential (CMAP) induced by single stimuli in both experimental groups (see Methods). In doing so, we found marked differences between SOD1 and control mice at P50 in tetanic force (Fig. 1I,J) but not at P30 (force: Suppl. Fig. 1H,I). Similarly, the single twitch force was also reduced in SOD1 mice at P50 (Fig. 1J). These observations demonstrate that the TA motor units’ function has been significantly compromised in SOD1 mice as early as P50.

Intriguingly, control mice exhibited a rapid decline in force during tetanic contraction, whereas the mutants maintained a constant level of reduced force under the same conditions (Fig. 1I). This observation suggests that a selective loss of the large Fast Fatigable (FF) motor units in SOD1 mice may be affected at the onset of behavioral deficits. This led us to investigate whether the proportion of Fast motor neurons in the TA motor pool has been altered. Fast motor neurons are considered motor neurons that belong to both Fast Fatigable (FF) and Fatigue Resistant (FR) motor unit (Kaplan et al., 2014; Manuel & Zytnicki, 2011). We used MMP9 immunoreactivity to label Fast motor neurons, as previously reported (Kaplan et al, 2014), together with ChAT immunoreactivity and retrograde labelling of TA motor neurons with CTb488 from the muscle (Suppl. Fig. 2A). However, we found no significant difference in the number of Fast motor neurons between SOD1 and control mice (Supp. Fig. 2A,B). In addition, the analysis of the individual twitch force from TA motor units revealed a selective loss of the large force units (Supp. Fig. 2C) likely corresponding to the recruitment of the FF motor units. Consistent with a previous report (Martínez-Silva et al., 2018), the majority of functional motor units lost in mutant mice belonged to FF type of motor units and some to FR type (Suppl. Fig. 2C), suggesting that the absence of SOD1 muscle fatigue could occur from failure of recruitment of FF units.

**Figure 2.**
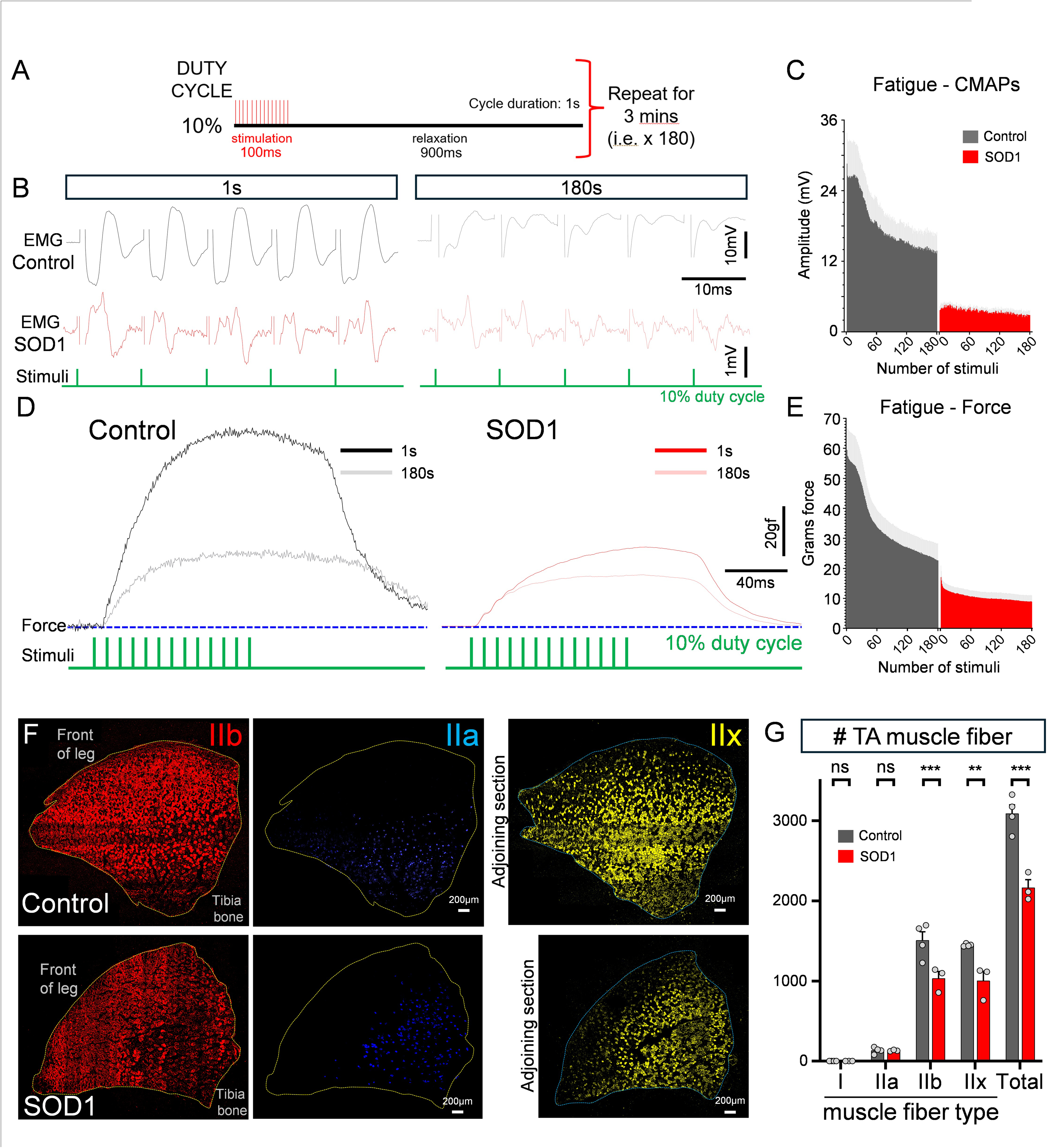
Loss of Fast motor units during onset of disease in SOD1-G93A male mice. (**A**) Stimulation protocol for fatigue test with 10% duty cycle for 3 minutes. The test was conducted with supramaximal stimulation intensity at 125Hz. (**B**) EMG recordings from a TA muscle during fatigue test in a control (black) and a mutant (red) mouse at P50. The response during the First test (first second [1s], in dark) and the Last test (180^th^ second, in lighter color) are shown for both control and SOD1 mice. Stimuli are shown in green. (**C**) Change of CMAP amplitude in the TA muscle during the fatigue test in control (black, N=4) and mutant (red, N=5) mice at P50. (**D**) Fused forces in the TA muscle during the fatigue test in a control (black) and a mutant (red) mouse at P50. First (1^st^ second, dark color) and Last (180^th^ second, lighter color) responses are shown for both mouse groups. (**E**) Change of tension force in the TA muscle during the fatigue test in control (black, N=4) and mutant (red, N=5) mice at P50. (**F**) Low magnification confocal images from transverse sections of TA muscle labeling Fast Fatigable (FF) muscle fibers with MyHC IIb (red), Fatigue Resistant (FR) fibers with either MyHC IIa (blue), or MyHC IIx (yellow) in a control and a mutant mouse at P50. Note that image showing IIx immunoreactivity was from an adjoining section to that used for IIb and IIa. (**G**) Number of TA muscle fiber type in control (black) and mutant (red) mice at P50. ** p<0.01, *** p<0.001, 2way ANOVA with Sidak multiple comparison *post hoc* test. All graphs show mean ± SEM.

We next investigated whether the CMAP is affected in the TA muscle and found a significant reduction in the CMAP amplitude in SOD1 mice at P50 (Fig. 1G,H). However, no significant differences were observed in CMAP at P30 (Suppl. Fig.1J,K). During the 2sec tetanic stimulation, SOD1 mice exhibited little change for the entire duration, manifested as a nearly constant CMAP amplitude (red graph in Fig. 1K). In striking contrast, control mice exhibited a rapid decline in amplitude (Fig. 1K), which was more pronounced when the CMAP amplitude was normalized to the first response (Fig. 1L, in grey). This reduced fatiguability in SOD1 provides additional support to the possibility that FF motor units are significantly reduced at this stage of disease. Together, these results demonstrate a substantial loss of Fast motor units that parallels extensive changes both in muscle force and fatiguability as early as P50. We next assessed neuromuscular junction (NMJ) integrity in the TA muscle. We quantified NMJ denervation by labeling pre- and post-synaptic elements with synaptophysin and α-Bungarotoxin (α-BTX), respectively (Fig. 1M). Notably, there was a significant reduction in SOD1 TA muscles compared to controls at P50 (Fig.1M,N and Suppl. Fig. 3D) but no overt changes at P30 (Suppl. Fig.1L,M). Taken together, these data demonstrate a significant loss of functional motor units and NMJ denervation in SOD1 mice as early as P50, which was not detected at P30, indicating that P50 can be considered the symptomatic onset of the disease in male SOD1-G93A mice.

### Changes in motor unit characteristics associated with behavioral dysfunction in SOD1 mice

Having established P50 as the onset of disease, we next asked how these changes could be associated with the reduction of the daily distance traveled by ALS mice. To do so, we developed an electrophysiological *in vivo* assay to emulate the function of TA muscle during free and voluntary movement. Under anesthesia, the CP nerve was stimulated at a high frequency (125Hz) (Hadzipasic et al., 2016) for a short period of time at a 10% duty cycle (Fig. 2A). The entire stimulation protocol was repeated for 3 minutes (Fig. 2A). The logic behind this test was based on our observations from the running wheel assay (Scurry Trac System; see Methods) that mice run on the wheel intermittently for several minute-sessions. We measured the contractile force and amplitude of CMAP and analyzed how these values changed throughout the course of the 3-minute stimulation period. We found that the amplitude of the CMAPs was reduced in SOD1 mice (Fig. 2B and Suppl. Fig.3A) but decayed at a slower rate compared to control mice (Fig. 2B,C). These observations provide additional support that FF motor units are lost. Similarly, although muscles from control mice generated twice the force of SOD1 muscles, it decayed rapidly during the 3-minute period (Fig. 2D,E and Suppl. Fig.3B,C). In contrast, the force produced by SOD1 mice exhibited a stagnant decay (Fig. 2E, red graph). Interestingly, the contractile force in control mice at the end of the stimulation (180s) resembled that of the mutant cohort at the beginning (1s) of the stimulation session (Fig. 2D; compare traces Control-180s with SOD1-1s). This data suggests that most of the motor units that would fatigue after the 3-minute period in control mice are lost in ALS mutants, leaving only fatigue-resistant motor units functional. Because the fatigue-resistant muscle fibers are low glycolytic (Herbison et al., 1982) and thus, are not readily applicable for short bursts of running, it is tempting to speculate that mutant mice at this age have difficulty running on wheels, and therefore, this impairment results in a reduced distance travelled per day, despite the fact that TA muscle can contract adequately during short periods of walking.

To characterize further NMJ denervation, we quantified the four muscle fiber types (I, IIa, IIb and IIx) in SOD1 and control mice in TA muscles at P50 (Fig. 2F). Rodents exhibit four main muscle fiber types: I, IIa, IIb and IIx according to Myosin Heavy Chain antibodies (Moon et al., 2017; Schiaffino & Reggiani, 1994; Whalen et al., 1981). The Slow (S) motor units consist of Type I fibers, whereas FR consists of Type IIa, FF motor units consist of Type IIb fibers, while IIx is considered an intermediate between FR and FF types. We found that TA muscle contained virtually no Type I fibers in either WT or ALS mice. Due to similar type of MHC antibodies for Type IIb and IIx, immunoreactivity was performed in adjoining sections for IIa, IIb and laminin in one section and IIa, IIx and laminin on an adjoining section (Suppl. Fig. 3E,F) in both WT and SOD1 TA muscles. We did not observe a significant difference in Type IIa fibers between WT and ALS TA muscles at P50 (Fig. 2F,G), however, in striking contrast, we found a significant reduction in both IIb and IIx muscle fiber types in SOD1 TA muscles (Fig. 2F,G), resulting in an overall ∼30% reduction of the number of fibers (Fig. 2G). These observations suggest a selective loss of TA IIb and IIx fiber types occurring as early as P50 in mutant mice. Taken together, the functional and morphological changes in motor units together with NMJ denervation likely contribute to motor units’ dysfunction and could account for the reduction in daily walking distance travelled by SOD1 male mice.

### Transcriptional changes in TA motor neurons at onset of disease

Having established P50 as the onset of disease, characterized by behavioral, physiological and morphological deficits, we hypothesized that transcriptional changes in the TA motor neurons in SOD1-G93A mice could play a significant role in the observed phenotype. To test this, we used laser microdissection and RNA sequencing (RNA-seq) followed by differential gene expression analysis to identify transcriptional changes in TA motor neurons of mutant mice compared to their control counterparts at two ages, P30 (considered pre-symptomatic stage) and P50 (considered onset of disease). Ten days prior to spinal cord harvesting and laser microdissection, we injected the fluorescent neurotracer CTb-555 into the TA muscle bilaterally to retrogradely label the somata of TA motor neurons (Fig. 3A). At P30 and P50, the L3-6 segments of the spinal cord were dissected under terminal anesthesia and flash-frozen (Fig. 3A). Using a cryostat, spinal cord sections were collected on special membrane slides used for laser microdissection (Fig.3A). Fluorescently labeled TA motor neurons were identified and outlined around the soma, and subsequently laser captured for RNA-seq analysis (Suppl. Fig. 4A_1-2_). A total of ∼100 large TA motor neurons (presumed to be α-motor neurons) were collected per mouse (N=4 mice per experimental group) (Suppl. Fig. 4B_1-2_) at P30 and P50. The quality of the RNA collected was measured and only samples with RIN (RNA Integrity Number) > 8 were included in the analysis. At P50, the mutant TA motor neurons revealed significant (FDR-adjusted p < 0.05) differences with 6 upregulated and 10 downregulated genes (Fig. 3B). The full transcriptomics data can be found at GEO GSE287329. Among the list of genes, the genes *Ddit3* (Ito et al., 2009), *Chchd10* (Bannwarth et al., 2014; Genin et al., 2019) and *Nefl* (Lu et al., 2015; Verde et al., 2021) were previously reported to be associated with ALS. Furthermore, *Nefl* has been reported to be upregulated in the cerebrospinal fluid of ALS patients (Lu et al., 2015; Verde et al., 2021). Importantly, when the same analysis was performed between the mutant and control cohort at P30, only *SOD1* was found to be significantly upregulated. In sum, these results indicate that the significant transcriptional changes in vulnerable TA motor neurons are observed at P50, but not P30, providing further support to our conclusion that P50 is the onset of disease. Moreover, these findings suggested that the transcriptional changes identified at P50 could be causally related to the motor unit dysfunction observed in SOD1-G93A mice.

**Figure 3.**
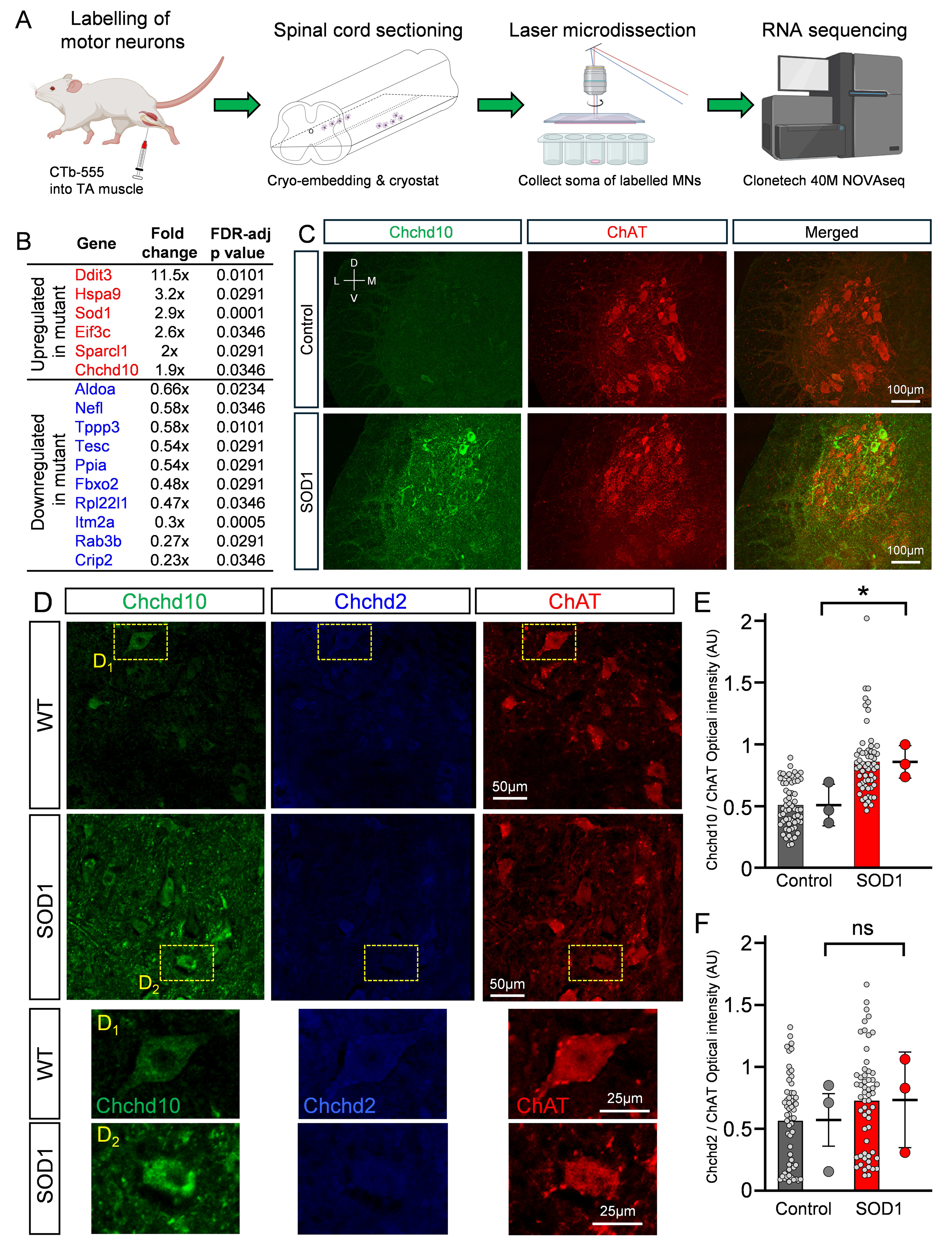
Transcriptional changes in TA motor neurons at onset of disease in SOD1-G93A male mice. (**A**) Diagram illustrating the experimental design and sequential steps taken to perform RNA-seq from TA motor neurons. (**B**) Differentially upregulated (in red) and downregulated (in blue) genes in mutant TA motor neurons compared to age-matched controls at P50, identified by RNA-seq. FDR-adjusted p < 0.05. (**C**) Z-stack projection of confocal images showing Chchd10 (green), ChAT (red) and merged immunoreactivity from a control mouse, and a SOD1 mouse (age: P50). D: dorsal, V: ventral, L: lateral, M: medial. (**D**) Higher magnification images of ChAT (in red), as a marker for motor neurons, Chchd2 (in blue) and Chchd10 (in green) for a WT and SOD1 mouse mutant at P50. Dotted boxes marked as D_1_ and D_2_ are shown at higher magnification for all three antibodies. The immunoreactivity experiment was performed side-by-side for WT and SOD1 sections and scanning parameters were identical for both genotypes. Quantification of optical intensity of Chchd10 (**E**) and Chchd2 (**F**) immunoreactivity normalized to ChAT fluorescent signal for control and mutant mice. Grey data points show individual motor neurons analyzed (n=60 motor neurons per genotype). Colored data points are averages per mouse (N=3 control and N=3 SOD1 mice). 20 motor neurons were analyzed per mouse for Control and SOD1 mice. Comparison was performed between averages from individual mice. ns: no significance, ns: not significant, * p=0.047, unpaired t-test. All graphs show mean ± SEM.

### Chchd10 is elevated during motor unit dysfunction in SOD1 G93A

Of the differentially expressed genes identified by RNA-seq at P50, we focused on *CHCHD10* in which pathogenic variants have been reported in familial ALS (Ajroud-Driss et al., 2015; Bannwarth et al., 2014; Kurzwelly et al., 2015; Kwan et al., 2026; Lehmer et al., 2018). Furthermore, mouse models of ALS have been developed based on these mutations in patients (Genin et al., 2019; Park et al., 2025; Ryan É et al., 2021). The unexpected finding of elevated level of *Chchd10* in the SOD1 mice led to the intriguing suggestion that *Chchd10* may play a functional role in the pathogenesis of SOD1-ALS. To explore this idea, we next investigated whether the upregulation in Chchd10 mRNA is reflected in changes at the protein level in spinal motor neurons. To determine whether Chchd10 protein is altered in SOD1 motor neurons, we quantified the optical intensity for Chchd10 staining and other immunoreactive signals in motor neurons from L4-L5 spinal cord sections using control and mutant mice at P50 (Fig. 3C). We observed a higher intensity expression of Chchd10 immunoreactivity in SOD1 mice compared to controls. To account for intensity differences due to depth of focal point and ensure robustness of results, we normalized the optical signal obtained by Chchd10 to the optical signal obtained by ChAT immunoreactivity and found a significant upregulation of Chchd10 expression in mutant motor neurons (Fig. 3D,E). Notably, the specificity of the Chchd10 antibody was tested and verified in Chchd10 knockout mice (Suppl. Fig. 4C), and ChAT immunoreactivity was not altered between control and SOD1-G93A motor neurons at P50 (Suppl. Fig. 4D). Since Chchd10 associates with the inner mitochondrial membrane and interacts with the closely related Chchd2 protein (Burstein et al., 2018), we also investigated whether Chchd2 was affected in SOD1 motor neurons. Immunoreactivity experiments revealed no significant changes in Chchd2 intensity, when its optical signal was normalized to ChAT signal between control and SOD1 motor neurons at P50 (Fig. 3D,F). In sum, reflecting the increase in mRNA levels, Chchd10 protein levels are upregulated in SOD1 spinal motor neurons at the onset of disease.

### Upregulation of Chchd10 protein is also evident in postmortem human SOD1 motor neurons

To establish the relevance of our observations in the mouse model to SOD1-ALS, we next assessed whether the aberrant upregulation of Chchd10 in SOD1-G93A mouse motor neurons also occurs in patient tissue. Using postmortem spinal cords from five SOD1-ALS patients and three non-neurological control subjects (Table 1), we observed a higher optical intensity of Chchd10 immunoreactivity in SOD1 motor neurons – identified by the vesicular acetylcholine transporter (VAChT) -compared to non-neurological controls (Fig. 4A). Quantification of the Chchd10 optical signal acquired by confocal microscopy and normalized to VAChT revealed significant increases for all SOD1 patients (Fig. 4B). Importantly, the intra-group variability of Chchd10/VAChT optical intensity amongst the motor neurons analyzed across the three controls and five SOD1 patients was low with no statistical difference observed across different spinal cords (Suppl. Fig.4E,F) allowing pooling of the entire data set for comparison. To test whether the increase in Chchd10 protein was restricted to motor neurons or is a more widespread phenomenon, we performed Western blot analysis from cerebral cortex of the three controls and five SOD1 patients and found a nearly three-fold increase in Chchd10 protein level (anti-mouse Chchd10, Millipore, Cat #: MABN1524, dilution 1;2000) in SOD1-ALS tissue (Fig. 4C,D). In contrast, Chchd2 proteins levels were not significantly altered between SOD1-ALS patients and controls (Fig. 4C,D). We confirmed this finding with a different Chchd10 antibody (anti-rabbit Chchd10, Proteintech, Cat #: 25671-1-AP, dilution 1:5000) in three control and four SOD1-ALS postmortem tissue samples (Suppl. Fig. 4G,H). These results provide evidence that the selective upregulation of Chchd10 protein in motor neurons in SOD1-G93A mice faithfully models the aberrant expression of Chchd10 in SOD1-ALS, suggesting a functional interaction between these SOD1 and Chchd10 -each independently implicated by genetics in the pathogenesis of ALS -and a convergent disease mechanism involving these 2 ALS-related proteins.

**Figure 4.**
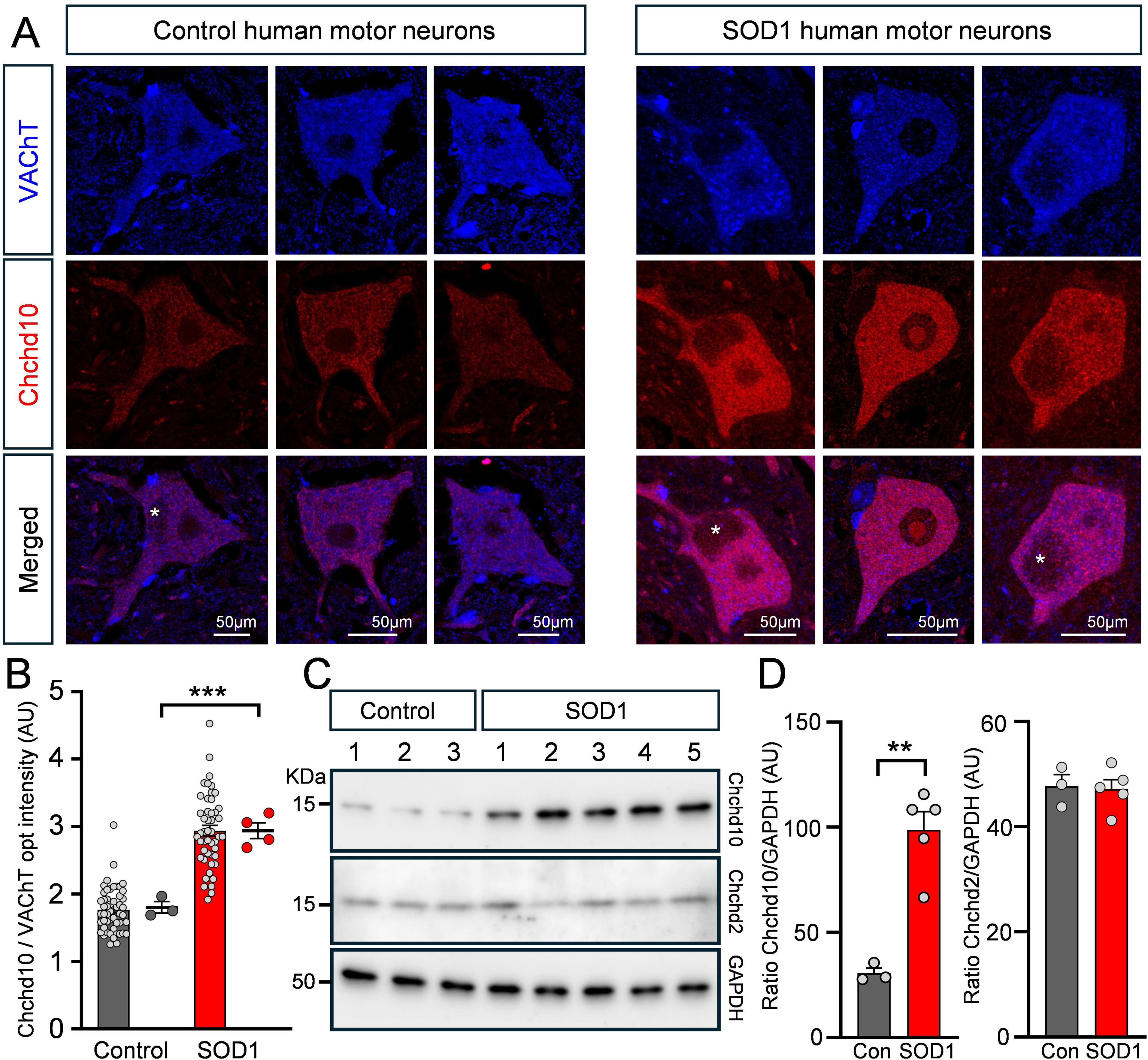
Increased levels of Chchd10 in SOD1 patients’ lumbar spinal cord. (**A**) Single optical plane confocal images from three lumbar spinal cord motor neurons labelled with VAChT (blue) and Chchd10 (red) in control (non-neurological) and SOD1 ALS patients’ postmortem tissue. Asterisk denotes vacuole structures due to long postmortem interval. (**B**) Quantification of the Chchd10 immunoreactive signal normalized to VAChT fluorescent signal, expressed in arbitrary units (AU) in control and SOD1 human motor neurons. Grey data points are from individual motor neurons, while colored data points show the average value from individual human spinal cords. Comparison was conducted between averages/human spinal cord. *** p=0.0007, unpaired t-test. (**C**) Western blot analysis for Chchd10, Chchd2, and GAPDH performed on lysates obtained from cerebral cortex of controls (N=3) and SOD1 (N=5) patients, showing increased levels of Chchd10 but not Chchd2 protein compared to controls. (**D**) Left graph: Quantification of Chchd10 normalized to GAPDH in control (N=3) and SOD1 (N=5) postmortem cortex. ** p=0.0012, unpaired t-test. Right graph: Quantification of Chchd2 normalized to GAPDH in control (N=3) and SOD1 (N=5) postmortem cortex.

**Table 1.** Tissue from ALS Patients and control subjects examined in this study.

| **Case No.** | **Age** | **Gender** | **Cause of death** | **PMI (hrs)** | **Pathological diagnosis** |
|---|---|---|---|---|---|
| Control 1 | 50s | M | Non-neurological | 15 | Normal |
| Control 2 | 70s | M | Non-neurological | 7 | Normal |
| Control 3 | 80s | M | Non-neurological | 16 | Normal |
| SOD1 patient 1 | 50s | M | ALS | 15.65 | SOD1 |
| SOD1 patient 2 | 30s | F | ALS | 5.17 | SOD1 |
| SOD1 patient 3 | 30s | F | ALS | 22.57 | SOD1 |
| SOD1 patient 4 | 80s | F | ALS | 8.4 | SOD1 |
| SOD1 patient 5 | 60s | M | ALS | 19.83 | SOD1 |

PMI = Post-mortem interval.

### *In vivo* treatment in mice with ASO against Chchd10 provides significant target engagement

To investigate the functional role of Chchd10 in the mechanisms underlying motor neuron dysfunction and degeneration in SOD1-ALS, we used an antisense oligonucleotide (ASO) to reduce Chchd10 levels *in vivo* in SOD1-G93A mice. With the goal of downregulating the levels of Chchd10 in motor neurons, we injected 2μl of ASO_Chchd10_ (10μg/μl) intracerebroventricularly (ICV) at birth (P0) in mutant and control animals and assessed Chchd10 protein levels in spinal cords at P50. We first examined the extent of the ASO uptake in the lumbar spinal cord using an antibody against the ASO backbone, which confirmed ASO uptake by all motor neurons, as well as other spinal interneurons (Fig. 5A). Target engagement was verified by Western blot (Fig. 5B,C). Furthermore, we also demonstrated a significant downregulation of the Chchd10 protein in motor neurons (Fig. 5D,E) and more broadly in spinal cords from control and mutant mice, confirming the efficacy of Chchd10 downregulation by the ASO. Importantly, we verified a consistent readout across motor neurons for all three experimental groups (control, SOD1 and SOD1+ASO_Chchd10_ mice), indicating no significant inter-variability across mice within every group (Suppl. Fig.5). These results demonstrate that a single ICV injection of the ASO at birth is sufficient to reduce the level of Chchd10 by ∼43% in motor neurons – assessed by immunohistochemistry (Fig. 5D), and by ∼45% throughout the spinal cord – assessed by Western blot (Fig. 5C). Thus, treatment of SOD1-ALS mice with an ASO, delivered ICV at birth, significantly downregulates Chchd10 protein in the spinal cord for at least two months, providing the opportunity to assess its effects on motor unit function and potential behavioral changes in the context of the SOD1-G93A phenotype.

**Figure 5.**
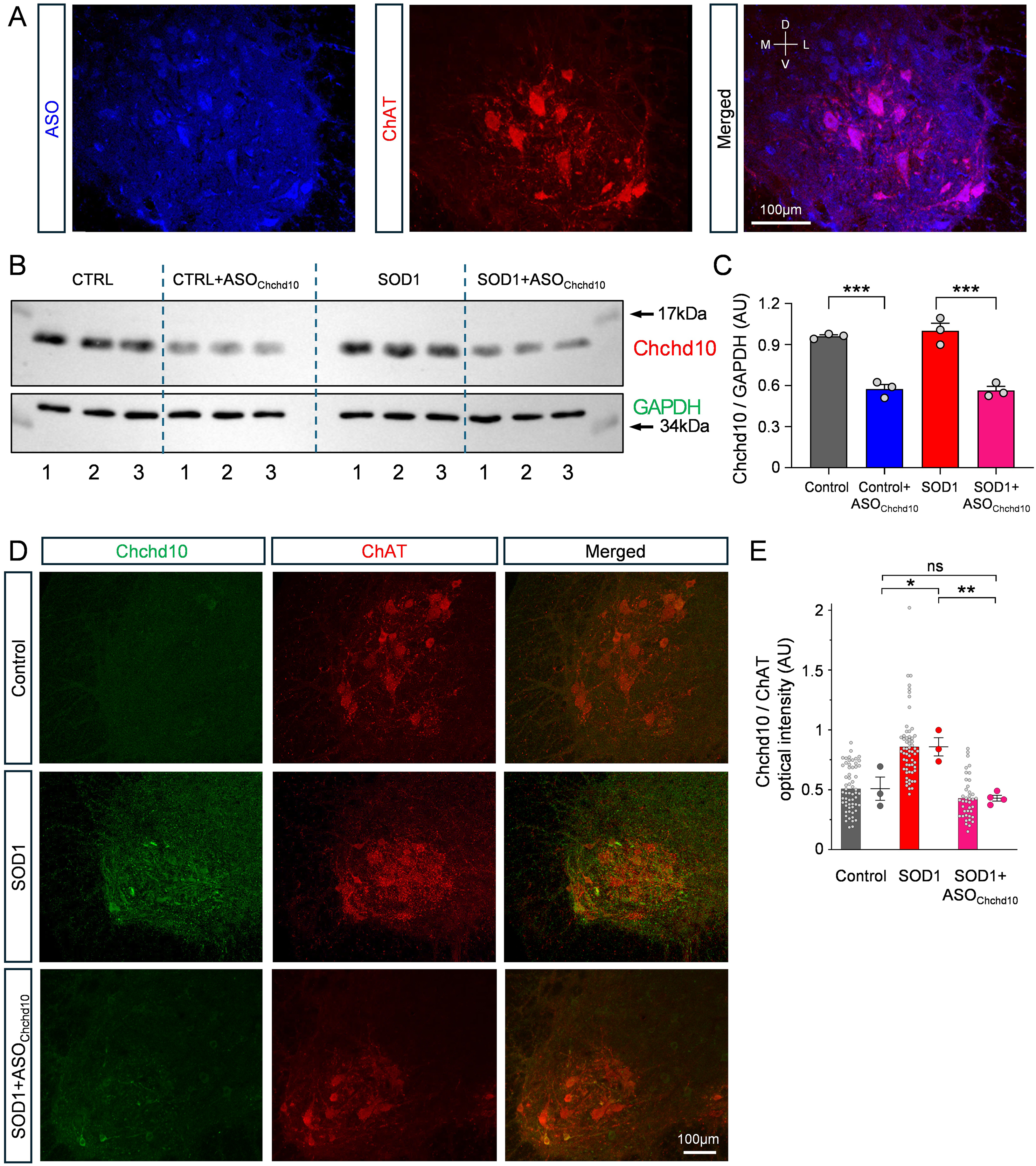
*In vivo* administration of ASO against Chchd10 reduces protein expression in mouse spinal cords. (**A**) Single optical plane confocal images from the ventral horn of L4 spinal cord against antibodies recognizing the ASO (in blue) and ChAT (in red). D: dorsal, V: ventral, L: lateral, M: medial. (**B**) Western Blot for Chchd10 and GAPDH of spinal cords from three mice for each experimental group at P50. (**C**) Quantification of Chchd10 protein levels normalized to GAPDH for the four experimental mouse groups: i) control, ii) control+ASO_Chchd10_, iii) SOD1, iv) SOD1+ASO_Chchd10_ (N=3 mice/group). *** p<0.001, OneWay ANOVA, Tukey’s *post hoc* test. (**D**) Single optical plane confocal images of Chchd10 (in green), ChAT (in red) and merged following immunoreactivity experiment in a SOD1 mouse treated with ASO_Chchd10_ at P0 and examined at P50. Scanning parameters were identical to those performed for images in Fig.5A. (**E**) Graph shows the ratio of Chchd10 fluorescent signal normalized to ChAT signal for control (grey), SOD1 untreated (red) and SOD1 mice treated with ASO_Chchd10_ (pink). Grey data points show individual motor neurons; colored data points show averages per animal (Control: n=60 motor neurons, N=3 mice; SOD1: n=60 motor neurons, N=3 mice; SOD1+ASO_Chchd10_: n=41 motor neurons, N=4 mice), OneWay ANOVA, Tukey’s *post hoc* test. All graphs show mean ± SEM.

### Downregulation of Chchd10 by *in vivo* treatment with ASO increases the number of motor units in ALS mice

To determine whether the increased levels of Chchd10 were contributing to motor unit dysfunction and degeneration or alternatively, represented a compensatory response to mutant SOD1 toxicity, we assessed the number and functional state of motor units in the SOD1-G93A mice after ASO-mediated downregulation of Chchd10, as well as any behavioral consequences in freely moving SOD1 mice. First, control and mutant mice were injected at P0 with ASO_Chchd10_ via ICV (2μl of 10μg/μl concentration) to downregulate Chchd10. In addition, a different set of control and SOD1 mice were injected with a non-targeting ASO (ASO_nt_) as a negative control. As positive control, we injected mice with an ASO targeting the human SOD1 (ASO_hSOD1_) (McCampbell et al., 2018). Treated mice were subjected to physiological and morphological assays as described above for untreated mice. Remarkably, we found that the number of functional TA motor units in the SOD1+ASO_Chchd10_ group was significantly increased compared to untreated SOD1 mice or SOD1 mice treated with ASO_nt_ (Fig. 6A,B). In contrast, the number of functional TA motor units did not show any significant change in control mice injected with either ASO_nt_ or ASO_Chchd10_ (Fig. 6B). Notably, the extent of rescue at P50 as measured by the number of functional motor units was similar in SOD1 mice treated with ASO_Chchd10_ and ASO_hSOD1_ compared to those treated with the control ASO (ASO_nt_) (Fig. 6A,B).

**Figure 6.**
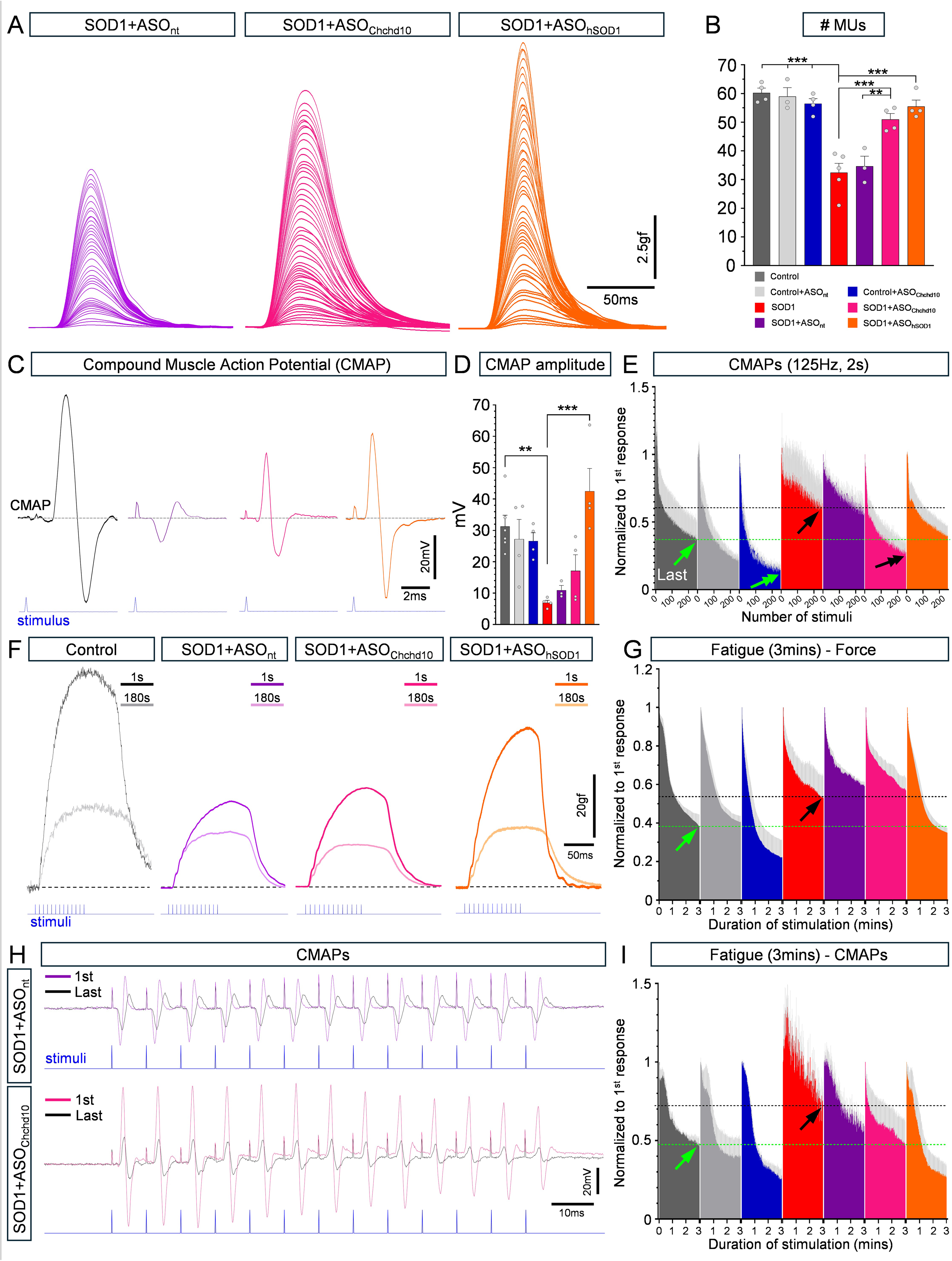
Downregulation of Chchd10 by *in vivo* ASO treatment rescues motor units in SOD1-G93A male mice. (**A**) Superimposed traces of forces produced in the TA muscle following incremental stimulation of the CP nerve in mutant mice treated with either: control ASO (ASO_nt_; nt: non-targeting; SOD1+ASO_nt_, purple), or ASO_Chchd10_ (SOD1+ASO_Chchd10_, pink), or ASO_hSOD1_ (SOD1+ASO_hSOD1_, orange) at P50. (**B**) The number of functional TA motor units in untreated controls (black, N=4)), control mice treated with ASO_nt_ (Control+ASO_nt_, grey, N=3), control mice treated with ASO_Chchd10_ (Control+ASO_Chchd10_, blue, N=4), untreated SOD1 mice (red, N=5), SOD1 mice treated with ASO_nt_ (SOD1+ASO_nt_, purple, N=3), SOD1 mice treated with ASO_Chchd10_ (SOD1+ASO_Chchd10_, pink, N=4) and SOD1 mice treated with ASO_hSOD1_ (SOD1+ASO_hSOD1_, orange, N=4) counted at P50. *** p<0.001, OneWay ANOVA, Tukey’s *post hoc* test. (**C**) CMAPs from TA muscle following supramaximal intensity stimulation (blue) of the CP nerve in a control mouse (black), a SOD1+ASO_nt_ mouse (purple), a SOD1+ASO_Chchd10_ mouse (pink) and a SOD1+ASO_hSOD1_ mouse (orange) at P50. Dotted line: baseline. (**D**) CMAP amplitude for all seven experimental groups at P50, as shown in (B). ** p<0.01, *** p<0.001, One Way ANOVA, Tukey’s *post hoc* test. (**E**) Temporal changes in CMAP amplitude (normalized to 1^st^ response) in the TA muscle during the 2 seconds trials in all seven experimental groups. Green dotted line denotes the last response in control mice (green arrow). Black dotted line denotes the last response in SOD1 untreated mice (black arrow). Double arrows (green and black) point to the last response in control with ASO_Chchd10_ (green double arrow) and SOD1 mice treated with ASO_Chchd10_ (black double arrow). (**F**) Fused muscle force during the first trial (1^st^ second, dark color) and last trial (180^th^ second, lighter color) during fatigue test for 3min in control (black), SOD1+ASO_nt_ (purple), SOD1+ASO_Chchd10_ (pink) and SOD1+ASO_hSOD1_ (orange) mice. Dotted line: baseline. (**G**) Normalized force during fatigue test for all seven experimental groups, as shown in (B). Green dotted line depicts the level of last response in control mice (pointed by green arrow). Black dotted line depicts the level of last response in untreated SOD1 mice (pointed by black arrow). (**H**) CMAP responses from TA muscle during the fatigue test in a SOD1+ASO_nt_ (purple) and a SOD1+ASO_Chchd10_ (pink) mouse at P50. First (1^st^ second, colored) and last (180^th^ second, black) are shown for both mice. (**I**) Change of normalized CMAP amplitude during the fatigue test in all experimental groups at P50. Control (N=4 mice), Control+ASO_nt_ (N=3), Control+ASO_Chchd10_ (N=4), SOD1 (N=4), SOD1+ASO_nt_ (N=3), SOD1+ASO_Chchd10_ (N=4), SOD1+ASO_hSOD1_ (N=4). Green dotted line depicts the level of last response in control mice (pointed by green arrow). Black dotted line depicts the level of last response in untreated SOD1 mice (pointed by black arrow).

Functional investigation of NMJs was assessed by analyzing the TA CMAP amplitude following stimulation of the CP nerve. We found that SOD1 mice treated with ASO_Chchd10_ exhibited increased CMAP amplitudes (Fig. 6C,D). We next challenged the function of NMJ for 2 seconds (at 125Hz stimulation frequency) and measured the changes in CMAP amplitude for all seven experimental groups. We found that the actual CMAP amplitude was increased in SOD1 mice treated with ASO_Chchd10_ (Suppl. Fig. 6F), while treatment with ASO_hSOD1_ provided nearly complete rescue (Suppl. Fig. 6F). Normalization to the first response revealed a rapid decay of CMAP in SOD1+ASO_Chchd10_ mice, similar to that observed in control mice, but not in untreated SOD1 mice or SOD1 mice treated with the control ASO (ASO_nt_) (Fig. 6E). Intriguingly, we observed that the normalized CMAP amplitude at the end of 2s period of stimulation (green dotted line in control mice and black dotted line in SOD1 mice, at the end of the 2secs period in Fig. 6E) was lower in both control and SOD1 mice treated with ASO_Chchd10_ (marked by double arrows in blue and pink graphs in Fig. 6E) compared with either control mice (dark grey graph in Fig. 6E) or SOD1 mice treated with ASO_hSOD1_ (orange graph in Fig. 6E). This observation suggests that the rescued motor units in SOD1-ASO_Chchd10_ group are likely FF-type. However, it also raises the possibility that sustained downregulation of Chchd10 may impact the normal function of motor units in healthy mice.

ASO_Chchd10_-treatment had no effect on the muscle force in SOD1 mice following either single or tetanic stimulation (Suppl. Fig. 6A-C). However, using a prolonged stimulation protocol indicative of fatigability (10% duty cycle at 125Hz for 3 minutes) that we described previously, we found that the force produced in SOD1+ASO_Chchd10_ mice was moderately increased and exhibited a similar rate of decay to that observed in untreated SOD1 mice cohort (Fig. 6F,G and Suppl. Fig. 6G). The rate of amplitude change for CMAPs changed similarly to that of control mice (Fig. 6H,I and Suppl. Fig. 6D,E,H) in contrast to the rate of decay in SOD1+ASO_nt_ mice. These results suggest that *in vivo* downregulation of Chchd10 rescues the number of motor units, likely to be FF-type, and provides a partial benefit in the function of rescued motor units in SOD1-G93A mice.

### Treatment with ASO_Chchd10_ improves NMJ denervation and provides behavioral benefit in ALS mice while genetic elimination of Chchd10 significantly extends lifespan of SOD1 mice

We next investigated whether downregulation of Chchd10 would mitigate NMJ denervation in ALS mice. Using immunohistochemistry, we found that ASO_Chchd10_ treatment resulted in significant improvement in NMJ innervation (∼85%) in TA muscles at P50 compared to ∼55% innervation in untreated ALS mice (Fig. 7A,B and Fig. 1N). To determine which type of motor units were rescued in SOD1+ASO_Chchd10_ mice, we performed an analysis of the frequency distribution of the force produced by motor units and found that most rescued TA motor units belonged to the force range of FR motor units (Fig. 7C) rather than FF-type, potentially explaining the limited effect of the ASO_Chchd10_ treatment on the TA tetanic force. These results together with the physiological findings suggest that ASO_Chchd10_ treatment significantly preserves innervation of motor units in the SOD1 mice.

**Figure 7.**
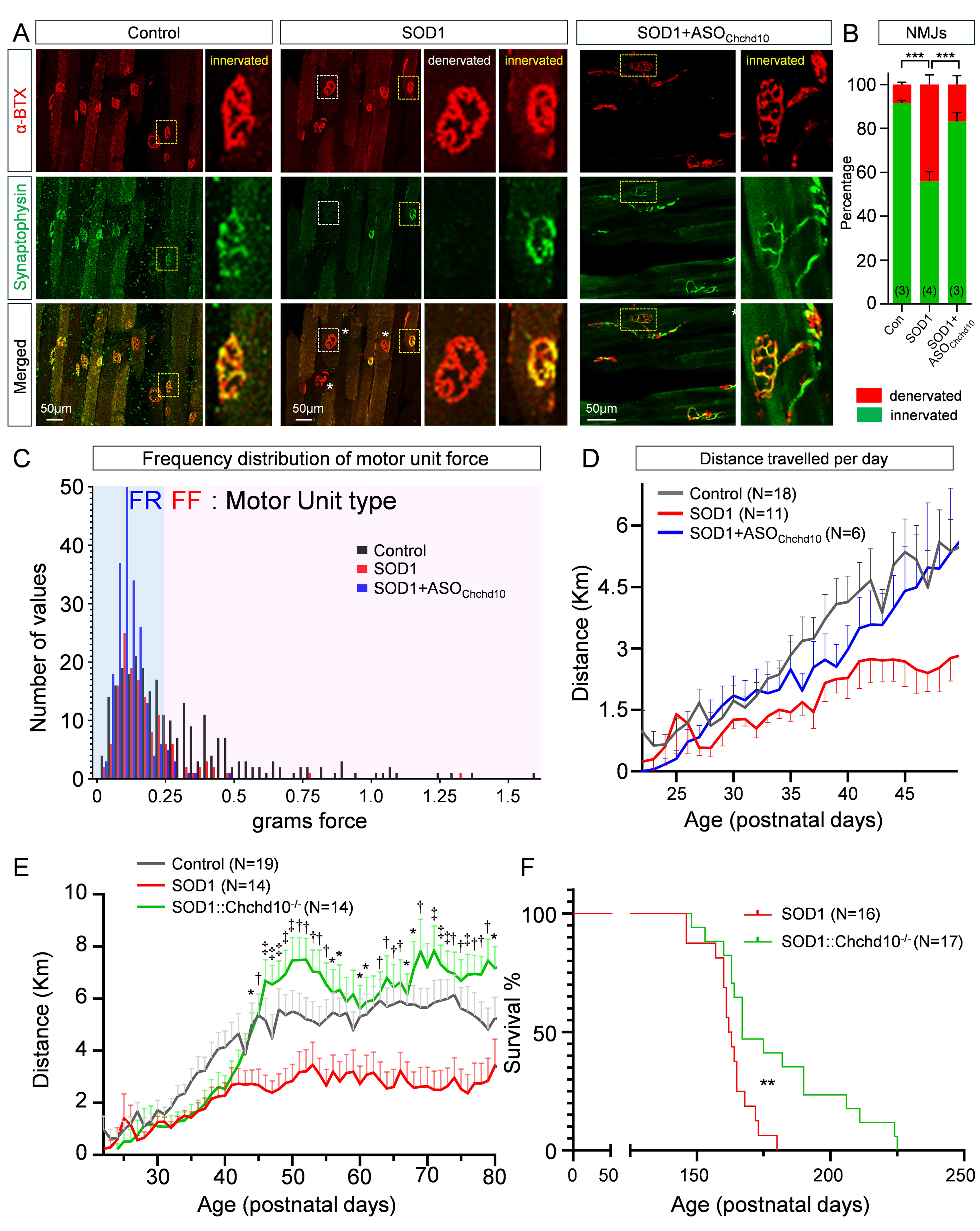
Downregulation of Chchd10 with ASO *in vivo* improves both NMJ denervation and daily walking in SOD1-G93A male mice. (**A**) Z-stack projection of confocal images showing α-BTX (red) and Synaptophysin (green) in NMJ synapses from TA muscles in a control, SOD1 and SOD1+ASO_Chchd10_ mouse at P50. Dotted boxes in yellow show NMJs at a higher magnification as insets. Note that * denotes denervated NMJs (absence of synaptophysin). (**B**) Quantification of NMJ coverage in the TA muscles from control (N=3), SOD1 (N=4) and SOD1+ASO_Chchd10_ mice (N=3) at P50. (**C**) Frequency distribution of individual TA motor unit twitch force in control (black, N=4), SOD1 (red, N=4), and SOD1+ASO_Chchd10_ (blue, N=4) mice at P50. The shaded areas show range of MU force for FR motor units in blue, and for FF motor units in pink. (**D**) Distance travelled per day per mouse in control (black, N=18), SOD1 (red, N=11) and SOD1+ASO_Chchd10_ (blue, N=6) mice. (**E**) Distance travelled per day per mouse in control (N=19), SOD1 (N=14) and SOD1::Chchd10^-/-^ (N=14) mice. Unpaired t-test between SOD1 and SOD1::Chchd10^-/-^ mice: * p<0.05, † p<0.01, ‡ p<0.001, Unpaired t-test with Welch’s correction. (**F**) Kaplan-Meier graph showing the significant increase in lifespan in SOD1 mice that were genetically knockout for Chchd10 (in green, N=17) compared to SOD1 mice (N=16). Only male mice were included in the behavioral and lifespan analysis. ** p=0.0046, Log rank (Mantel-Cox) test.

We also investigated whether ASO_Chchd10_-mediated motor unit improvement can provide behavioral benefit in SOD1 mice. To this end, we subjected SOD1+ASO_Chchd10_ mice to the running wheel assay to determine whether there was an improvement in distance travelled per day. Strikingly, we found that treated mutant mice exhibited a marked ∼30% increase compared to controls (Fig. 7D), suggesting that the rescue of motor units via Chchd10 downregulation improves overall motor function and the mutant animals’ ability to walk voluntarily.

Finally, to assess whether Chchd10 upregulation influences the long-term behavior and lifespan of SOD1-G93A mice, we took a genetic approach, crossing the SOD1-G93A transgene into the Chchd10 knockout (Chchd10^-/-^) background. On the running wheel assay, SOD1::Chchd10^-/-^ male mice showed a significant improvement in the distance travelled daily compared to SOD1-G93A male mice (Fig. 7E). Most strikingly, however, genetic elimination of Chchd10 resulted in a significant improvement in the lifespan of SOD1 mice (Fig. 7F), with some SOD1::Chchd10^-/-^ mice living nearly two months longer (∼225 days) than SOD1-G93A mice (∼170 days). In summary, these findings demonstrate that mutant SOD1-dependent upregulation of Chchd10 contributes to the toxic gain of function mechanisms that underly motor neuron dysfunction and degeneration in SOD1-ALS and suggest a functional interaction between these two ALS-related proteins, each independently implicated by genetics in the pathogenesis of ALS. These data have significant implications, suggesting that Chchd10 may be a viable therapeutic target in SOD1 patients and possibly other forms of ALS.

## DISCUSSION

Pathogenic variants in *SOD1* and in *CHCHD10* are each established causes of familial ALS, yet the two genes have not previously been connected, and the proteins they encode are not known to act in a common pathway. Our results link them. An unbiased transcriptional analysis of vulnerable motor neurons at the onset of disease in SOD1-G93A mice revealed selective upregulation of Chchd10 before motor neurons are lost, and the same increase was present in spinal motor neurons and cerebral cortex from patients with SOD1-ALS. Reducing Chchd10 with an antisense oligonucleotide (ASO) restored the number of functional motor units to a level similar to that achieved by an ASO against human SOD1, improved neuromuscular junction (NMJ) innervation and increased voluntary movement, and genetic deletion of Chchd10 improved movement and extended survival. Because reducing Chchd10 rescued motor units and improved movement, and its deletion extended survival, the rise in Chchd10 cannot be a bystander change or a protective compensatory response; it contributes to the pathology and is best understood as a pathogenic step downstream of mutant SOD1. Two genes independently implicated in ALS by human genetics therefore converge on a shared pathway leading to selective motor neuron dysfunction and degeneration.

The physiological setting in which this pathway operates is itself informative. In male SOD1-G93A mice, the first behavioral deficit, at about P40–P50, coincided with a ∼40% reduction in functional tibialis anterior motor units, preferential loss of large, fast-fatigable (FF) units, reduced compound muscle action potentials and NMJ denervation, without detectable loss of α-motor neuron somata. This agrees with earlier evidence for preferential early loss of FF units (Hegedus et al., 2007; Hegedus et al., 2008) and for hypoexcitability of large fast-contracting units that precedes denervation (Martínez-Silva et al., 2018), and it indicates that failure of motor unit function, rather than motor neuron death, accounts for the earliest motor impairment. Profiling a distinct, vulnerable motor neuron pool at a defined stage probably also explains why only 16 genes were differentially expressed at P50, and only *SOD1* itself at P30, in contrast to the longer lists obtained from mixed populations (Bandyopadhyay et al., 2013; Perrin et al., 2005) in which a causal driver can be diluted among adaptive changes. Lowering Chchd10 restored motor unit number, predominantly within the force range of fatigue-resistant units, and improved NMJ innervation, but only partially normalized fatigability and did not increase markedly twitch or tetanic force. Chchd10 elevation therefore accounts for a substantial part, but not all, of the dysfunction of vulnerable units.

How might excess Chchd10 injure these neurons? CHCHD10 and its paralog CHCHD2 reside in the mitochondrial intermembrane space, where they associate with the MICOS and prohibitin complexes at cristae junctions and support respiration (Bannwarth et al., 2014; Burstein et al., 2018; Genin et al., 2022; Genin et al., 2016; Straub et al., 2018). Several observations indicate that pathogenic *CHCHD10* variants act through a toxic gain of function rather than loss of function: knock-in S55L mice develop disease through CHCHD10–CHCHD2 aggregates and a maladaptive mitochondrial integrated stress response, whereas *Chchd10* ablation does not produce disease (Anderson et al., 2019); heterozygous loss-of-function variants in *CHCHD10* are not a highly penetrant cause of ALS; and CHCHD10 protein is elevated in the cerebrospinal fluid of symptomatic and presymptomatic variant carriers (Kwan et al., 2026). Both CHCHD10 and CHCHD2 can form amyloid fibrils *in vitro*, and disease-associated mutations promote alternative fibril structures, raising the possibility that increased abundance of the wild-type protein can itself be harmful (Lv et al., 2025). Chchd2 was unchanged in SOD1 mouse motor neurons and in SOD1-ALS cortex, so mutant SOD1 would be expected to shift the balance between the two paralogs. We propose that mutant SOD1 raises CHCHD10 beyond the capacity of its binding partners, favoring aberrant self-association, cristae remodeling and activation of stress signaling such as OMA1-dependent cleavage of OPA1 (Liu et al., 2020; Shammas et al., 2023), with particularly severe consequences for large FF units that have high bioenergetic demands.

The link between SOD1 and CHCHD10 is especially notable because both forms of ALS lie outside the TDP-43 proteinopathy that characterizes approximately 95% of cases (Arai et al., 2006; Neumann et al., 2006). TDP-43 inclusions are absent in SOD1-ALS (Mackenzie et al., 2007; Tan et al., 2007) and were absent on neuropathological examination of a large CHCHD10 p.R15L pedigree (Kwan et al., 2026). By functionally connecting two of these outliers, our data indicate that motor neurons can degenerate through a mitochondrial route that does not involve TDP-43 pathology, and they raise the possibility that TDP-43-negative ALS is a mechanistically coherent group rather than a collection of exceptions.

These findings have therapeutic implications that can be tested with agents already in clinical use or development. Tofersen, an ASO that lowers SOD1 levels, was approved by the US Food and Drug Administration in April 2023 for SOD1-ALS on the basis of a reduction in plasma neurofilament light chain (FDA, 2023). In parallel, ASOs that lower CHCHD10 have entered human testing: an open-label phase 1/2 study of an individualized ASO, nL-CHCHD-001, in patients with ALS due to the CHCHD10 p.R15L variant is under way (ClinicalTrials.gov NCT07095686). Our results suggest that CHCHD10-directed therapy may also benefit patients with SOD1-ALS, whose disease is not caused by a *CHCHD10* variant. Because Chchd10 lies downstream of mutant SOD1, its lowering could be combined with SOD1 lowering to act on both the initiating toxic protein and a downstream effector of motor unit degeneration, which may be of particular value if SOD1 lowering alone proves insufficient. Chchd10 lowering might also be explored as an alternative where SOD1-directed treatment is unavailable or incompletely effective. In our experiments, Chchd10 and SOD1 ASOs rescued the number of functional motor units to a similar extent, but the SOD1 ASO produced more complete recovery of NMJ transmission, so we regard adjunctive use as the more defensible near-term hypothesis. Practical considerations are favorable but require caution. An approximately 45% reduction of Chchd10 in the spinal cord was sufficient for benefit, and Chchd10 ablation is tolerated in mice (Anderson et al., 2019). However, sustained Chchd10 lowering in otherwise healthy mice modestly altered CMAP decay during repetitive stimulation, so a therapeutic window must be defined. Finally, CSF CHCHD10, which is elevated in carriers of pathogenic variants (Kwan et al., 2026), is a candidate pharmacodynamic biomarker whose behavior in SOD1-ALS remains to be determined.

Several limitations bear on interpretation. Experiments were performed in male mice carrying a high-copy SOD1-G93A transgene, and sex and transgene dose may influence the timing and magnitude of the effects. The ASO was delivered at birth, so we have shown prevention or delay of motor unit failure but not reversal; whether treatment after disease onset is beneficial, which is the clinically relevant question, is unknown. Both the ASO and gene deletion reduce Chchd10 in all cell types, so we cannot yet say whether its toxicity is cell-autonomous in motor neurons or also involves muscle or glia.

In conclusion, we have identified a convergent, mitochondria-centric axis through aberrant increase of Chchd10 as a druggable effector of motor unit degeneration downstream of SOD1 mutation. Our data support a toxic gain-of-function model wherein SOD1 dependent elevation of Chchd10 disrupts mitochondrial function to drive early motor unit failure without TDP-43 involvement. These insights connect two genetically distinct forms of ALS through a shared mitochondria-centered pathway and point to combined SOD1- and CHCHD10-targeted strategies to preserve motor unit and neuromuscular function in ALS.

## METHODS

### Ethical Approval

All procedures have been conducted in accordance with the National Institutes of Health Guidelines regarding Care and Use of Animals and have been approved by the Columbia Animal Care and Use Committee (IACUC).

### Mice

Mutant SOD1 G93A (B6.Cg-Tg(SOD1-G93A)1Gur/J, JAX stock: 004435) males were bred with wild type (C57BL6/J, JAX stock: 000664) females to produce mutant and wild type littermates (to be used as controls). Only male mice were utilized for the current experiments to reduce variability in pathology (Alves et al., 2011; Choi et al., 2008). The genotype of mice was verified using standard PCR using tail samples as suggested by Jackson Laboratory. The endpoint was determined by the loss of ability of the mouse to right itself under 10 seconds after being placed on its back. Chchd10 knockout mice were obtained from JAX (C57BL/6J-Chchd10^em5Lutzy/J^; JAX stock:028694). Genotyping was verified according to the protocol offered by JAX.

### qPCR Protocol for hSOD1 Copy Number

The quantification of the transgene copy numbers was performed using quantitative PCR by determining the difference in threshold cycle (ΔCt) between the transgene (hSOD1) and a reference gene. Glyceraldehyde-3-phosphate dehydrogenase (GAPDH) was used as the reference gene. The primers used were: Loading Control (mGAPDH): AATGTGTCCGTCGTGGATCTGA (forward) and GATGCCTGCTTCACCACCTTCT (reverse). The primers for Hsod1 transgene were: (hSOD1-EJ1-2F): GAGCAGAAGGAAAGTAATGGACCAGT (forward) and (hSOD1-E2R): ATGGAATCCATGCAGGCCTTCA (reverse).

The tail DNA preparation is as follows: Add to the tail snips 300μl of lysis buffer (consisting of: 100mM Tris, pH 8.0, 5mM EDTA, 0.2% SDS, 200mM NaCl and 100μg/mL Proteinase K added freshly). We incubate at 55°C in Thermomixer at 1400rpm shaking for 1 hour. We add equal volume of phenol (25 parts): chloroform (24):isoamyl alcohol (1). Following adequate vortexing, centrifuge at 14K RPM for 5min. Then, transfer upper aqueous layer to new tube. Add 1:10^th^ volume (25μl) 3M NaOAc (pH 5.2) and vortex adequately. Add 3 volumes of ice cold 100% EtOH and vortex adequately again. Centrifuge at max speed for 20min at 4°C. Then remove all traces of 100% ethanol and wash pellet with 200μl ice cold 70% EtOH. Centrifuge for 5 min at 7,400 x g. Remove supernatant and dry pellet briefly. Dissolve pellet in 50 μl of sterile deionized water. Determine concentration of DNA with Nanodrop spectrophotometer and dilute DNA to 1 ng/μl.

PCR setup samples in triplicate and make Master Mixes of SYBR, primers and water. Then add gDNA directly to plate. Each Rxn consists of: SYBR Green Mix (2x), 12.5 μl; Primer F (2 μM), 2.5 μl (0.2 μM); Primer R (2 Mm), 2.5 μl (0.2 μM), dH_2_O 5.5 μl; gDNA (0.5ng/μl), 2.0 μl (thus, 25.0 μl in total). Add 23 μl master mix per well with cDNA. The plate setup is as follows: i) set 520nm filter to SYBR, ii) sample volume to 25 μl, iii) set background to ABI, iv) and set cycling conditions: 95°C for 10min, 95°C for 20sec, 58°C for 20sec, 72°C for 20sec (last three x40 cycles). The copy number was calculated from the formula = 23 ± 2^|Exp(Ct_hSOD1_-Ct_GAPDH_) -Ctrl(Ct_hSOD1_-Ct_GAPDH_)|. All our mutant SOD1-G93A mice included in this study had a minimum of 19 copies.

### Running wheel assay

Both mutant and control littermate male mice were individually housed in a rat cage (since the Scurry Trac system was too large in size to be accommodated in a mouse cage) with running wheel and tracker from P22/23 until the endpoint. The distance travelled was continuously recorded using Scurry Activity Monitoring Software (model 86165, Lafayette Instrument) and data was plotted as distance (kilometer) travelled per 24hr periods. In rare occasions when the magnet on the wheel was displaced, rendering the meter ineffective, the data set for that period were excluded from the analysis. Food and water were provided and accessible *ad libitum*, in a standard 12/12h day/night cycle.

### Spinal cord immunohistochemistry and confocal analysis

In experiments requiring labeling of the TA motor neurons, the TA was injected with cholera toxin B subunit (CTb) conjugated to Alexa-488 (Invitrogen) ∼5 days prior to the time of assessment. While the animals were anesthetized with isoflurane, the hindlimb was shaved and a small incision was made for injection. Under sterile condition, a fine-pulled glass microelectrode (P-1000 puller, Sutter Instruments) was used to inject 1µL of 2% conjugated CTb diluted in phosphate buffer saline (PBS). The incision was then sutured. Approximately 5 days post-injection, animals were terminally anesthetized with Avertin and subsequently transcardially perfused with PBS followed by 4% PFA and the dissected spinal cords were post-fixed in 4% PFA at 4°C overnight.

To assess number of TA α-motor neurons, L3-6 segments of the spinal cord were embedded in 5% Agar and cut into 100µm transverse sections on the vibratome. Every section was collected and blocked with 10% normal donkey serum in 0.01M PBS with Triton X-100 (PBS-T; pH7.4) for an hour and then incubated with primary antibody ChAT (goat, 1:100, Millipore) in blocking solution overnight at room temperature using a free-floating method as we have previously published (Fletcher et al., 2017). The sections were then washed with PBS-T and incubated with anti-goat Cy5 (1:250, Jackson ImmunoResearch Laboratories) for 3 hours at room temperature. The sections were washed with PBS and all sections were mounted on glass slides using 70% glycerol/30% PBS used as an anti-fading agent. To assess the number of Fast TA motor neurons, primary antibodies MMP-9 (goat, 1:500, Millipore) and ChAT (rabbit, 1:1000, Covance) and appropriate species-specific secondary antibodies (1:250, Jackson ImmunoResearch Laboratories) were used.

To quantify the level of Chchd10 in motor neurons, L3-6 segments of the spinal cord from transcardially perfused (4% PFA) animals were cryopreserved in sterile 30% sucrose overnight and embedded in Optimal Cutting Temperature compound (OCT). 30µm transverse sections were cut on the cryostat. Same steps mentioned above were followed using primary antibodies ChAT (goat, 1:100, Millipore), Chchd2 (mouse, 1:100; 66302-1-Ig; Proteintech), Chchd10 (rabbit, 1:200, 25671-1-AP, Proteintech) and appropriate species-specific secondary antibodies (1:250, Jackson ImmunoResearch Laboratories).

Sections were imaged on SP5 or SP8 Leica confocal microscopes with 20x dry objective. All images were analyzed in LAS X software (Leica). For TA α-motor neuron counts, z-stack images of the whole section at 2µm intervals were taken and the number was quantified by counting all the number of CTb positive MNs with ChAT boutons and a size greater than 340µm². To establish the size distribution of motor neurons, the soma area was measured for motor neurons on the plane in which the nucleus was clearly visible (P50, 200 motor neurons/mouse, N=4). The ratio of Fast TA motor neurons was obtained by counting all MMP9+, CTb+ α-motor neurons over the total number of α-motor neurons.

### Physiological Assays of functional motor units

Mice were anesthetized (isoflurane) and body temperature controlled (38°C) using a heating pad connected to a rectal temperature probe. After shaving the skin area, an incision was made and the biceps femoris was retracted to expose the tibialis anterior (TA) and the common peroneal nerve. The distal TA tendon was cut as close as possible to the metatarse and the muscle was isolated up to the knee. The freed tendon was tightly attached to a force transducer (2-CH Force Transducer, model # 400-AMP-2CH with a sensor head: # 402C-HD, Aurora Scientific, Canada) using a silk suture. A pair of silver wires used for EMG recording were inserted into the belly of the TA. The ankle and the knee were then stabilized using clamps and the common peroneal nerve was placed on a bipolar silver hook electrode for stimulation. The other distal branches of the sciatic nerve were sectioned to prevent contraction of other muscles. All recordings were collected either without filtering or using a highpass 0.1Hz filter (Cyberamp, Molecular Devices). The recordings were fed to an A/D interface (Digidata 1440A, Molecular Devices) and acquired with Clampex (v10.2, Molecular Devices) at sampling rate of 50kHz. Analysis was conducted using Clampfit (v11.1, Molecular Devices).

The number of functional motor units was measured by stimulating the CP nerve using a stimulus isolator (A365, current stimulus isolator, WPI, Sarasota, FL) at 1Hz in small intensity increments until the force recorded from the TA and the EMG amplitude has reached its maximum value. The current at this point multiplied by 1.5 was used as supramaximal stimulation intensity. On Clampfit, the recorded traces were adjusted for baseline and the standard deviation (SD) for the baseline was calculated. Recruitment of each additional MU was determined if the peak for a voltage trace was greater than 2 SDs of the baseline from the previous trace. All resulting voltage recordings from the force transducer were converted to force (grams force) for analysis. The difference between each additional motor unit trace at the peak was then used to calculate individual motor unit twitch force. To elicit maximum twitch force, the common peroneal nerve was stimulated using supramaximal intensity at 125Hz for 2seconds. To test for fatiguability of the motor units in the TA, a 10% duty cycle (100ms stimulation + 900ms rest) stimulation paradigm at 125Hz with supramaximal intensity was applied to the common peroneal nerve and continuously repeated 180 times (or 3 minutes). All EMG amplitudes from the recordings were measured from peak to peak for analysis.

### Neuromuscular junctions and fiber type analysis

For NMJ analysis, uninjected TA from transcardially perfused (4% PFA) animals were collected, cryopreserved (30% sucrose, overnight) and embedded in OCT. 20µm sections were cut on the cryostat, parallel to the fibers. The sections were stained with αBTX conjugated to Alexa-555 (1:500, Invitrogen) in PBS for 20 minutes. The sections were washed with PBS and permeabilized with ice-cold methanol for 2 minutes and washed with PBS again. The sections were then blocked with 10% normal donkey serum in 0.01M PBS with Triton X-100 (PBS-T; pH7.4) for 1 hour and stained with primary antibody Synaptophysin (guinea pig, 1:200) at 4°C overnight. The following day, the sections were washed with PBS at room temperature and stained with secondary antibody anti-guinea pig Alexa-488 (1:500, Jackson ImmunoResearch Laboratories) for 1 hour. Afterwards, the sections were washed with PBS and covered using 70% glycerol/30% PBS. Sections were imaged on SP5 or SP8 Leica confocal microscopes with 10x dry objective with z-stack images of the whole section at 3µm intervals. Maximum projection of images was analyzed in ImageJ software using a script generated by Dr. Hynek Wichterle (Columbia University) to measure the percent of each NMJ α-BTX labeling covered by Synaptophysin signals. NMJs with less than 10% coverage were considered denervated.

For fiber type analysis, uninjected TA were collected from mice without perfusion and flash frozen in OCT. 15µm sections were cut on the cryostat, perpendicular to the fibers at the belly of the TA muscle. The sections were blocked with mouse-on-mouse blocking reagent (Vector Laboratories) in PBS for 1 hour in room temperature and washed with PBS. Then the sections were incubated in primary antibodies for MyHC IIb (mouse IgM, 1:100, Developmental Studies Hybridoma Bank [DSHB], Ab Registry ID: AB_2266724), MyHC IIa (mouse IgG1, 1:100, DSHB, Ab Registry ID: AB_2147165), MyHC IIx (mouse IgM; 1:50, DSHB, Ab Registry ID: AB_2314830), MyHC I (mouse IgG2b, 1:100, DSHB, Ab Registry ID: AB_10572253), laminin (rabbit, 1:1000, ThermoFisher) in PBS with 0.5% Bovine serum albumin (BSA) for 1hour. Muscle fiber sections were processed for I, IIa, IIb and laminin or IIa, IIx and laminin. Sections were washed with PBS and stained with anti-rabbit Dy405 (1:250, Jackson ImmunoResearch Laboratories) and isotype specific secondary antibodies (1:1000, Invitrogen) in PBS with 0.5% BSA and 5% normal goat serum for 2 hours. After washing with PBS, the sections were covered using 70% glycerol/30% PBS. Sections were imaged on SP8 Leica confocal microscope with 10x dry objective in a tile scan with z-stack images of the whole section at 5µm intervals. Maximum projection of images was analyzed in ImageJ software to measure the number of fibers for each MyHC subtype.

### Laser microdissection and RNA extraction

Tibialis Anterior (TA) motor neurons innervating the TA muscle, were retrogradely labeled *in vivo* by intramuscular injection of cholera toxin B subunit (CTb) conjugated to Alexa 555. Mice were anesthetized by isoflurane inhalation. The muscle was exposed and injected with ∼1µl of 2% CTb-Alexa 555 in PBS using a finely pulled glass microelectrode. The CTb was delivered by pressure to an adapted micro-syringe. The incision was closed with sutures. The spinal cord was harvested at P30 or P50 and, following verification by fluorescence of accurate injection of CTb in the muscles, the L4-L5 spinal cord segments embedded in Tissue-Tek OCT Compound, flash frozen and then stored at -80°C. The tissues were cryosectioned (14µm), mounted on PALM Membrane Slides 1.0 PEN (Zeiss) and dehydrated in 95% ethanol for 15 seconds. Care was taken not to allow thawing of the spinal cord prior to air-drying in order to avoid degradation of RNA. Upon air-drying (∼30s), individual motor neurons were immediately microdissected using a Zeiss/PALM laser-dissection microscope. Approximately 50 motor neurons were collected from one side of the spinal cord. Biological quadruplicates for each condition were further analyzed. Further details have been previously reported (Simon et al., 2017). For RNA-seq, total cellular RNA was isolated from laser captured motor neurons using Absolutely RNA Nanoprep Kit (Stratagene). cDNA amplification and labeling was performed with WT-Ovation Pico RNA Amplification System (NuGen), and probes were hybridized to mouse WG-6 v2 expression beadchip (Illumina). Raw data were translated into intensities with Illumina Genome Studio. Intensities were normalized with Lumi (Du et al., 2008) using the Variance Stabilizing Transformation method (Lin et al., 2008) followed by Robust Spline Normalization (Workman et al., 2002) and filtered for probes with detection p values ≤ 0.05. Differential expression was analyzed with Limma with a significance cutoff of the Benjamini-Hochberg false discovery rate set at ≤ 0.05.

### RNA sequencing

#### Pre-processing

Raw sequencing data was aligned to the mm10 reference transcriptome using Kallisto. Gene level counts were then used for all downstream differential expression analyses. Potential gene confounders/background detection genes were then removed using a regular expression searching for patterns “^Gm|LOC” (poorly annotated gene models), “Hbb” (hemoglobin genes), “-ps” (pseudogenes), and “^mt-” (mitochondrial genes). After this removal, samples with > 5 million total reads were kept for differential expression analysis.

#### Differential expression

All differential expression analysis was conducted between pairs of groups using the edgeR software package (Robinson et al., 2010) with the glmQLFit option with BH correction for multiple comparisons. For each comparison, genes were pre-filtered to those that had a mean Counts per million value of at least 200 in at least one of the comparison groups. Pairwise comparisons included all combinations of the following: TA motor neurons at P30 and P50 for Wild Type and SOD1-G93A genotypes. For all differential gene expression analyses, FDR correction was applied across all genes using the Benjamini-Hochberg procedure as implemented in edgeR.

### Western Blot for mouse tissue

The spinal cord from control (N=3), SOD1 (N=3), control+ASO_Chchd10_ (N=3) and SOD1+ASO_Chchd10_ (N=3) mice at P50 was removed under the microscope and terminal anesthesia conditions. The proteins were homogenized in lysis buffer (150 mM NaCl, 1% Triton, 2 mM EDTA, 50 mM Tris, pH7.4). 20 μg protein extract was electrophoresed on a 12% SDS-PAGE gel and blotted for 40 mins to a PVDF membrane. The membranes were blocked for 1 hour with 5% skim milk and then probed with rabbit anti-Chchd10 (1:10,000), rabbit anti-GAPDH (1:25,000) in blocking buffer overnight at 4°C. Subsequently, the membranes were washed 3 times with PBS and incubated with appropriate HRP-conjugated secondary antibodies (Jackson ImmunoResearch Laboratories) in PBS-T for 1 hour at room temperature. After 3 sequential 10 mins washes, enhanced chemiluminescence (GE Healthcare, Lifesciences) was used for visualization.

### ASO administration in mice

All antisense oligonucleotides (ASO_Chchd10_, ASO_hSOD1_ or ASO_nt_) were synthesized, tested and validated by IONIS. Their sequence is as follows: ASO_hSOD1_ (Human SOD1) 5’-AGTGTTTAATGTTTATC-3’; ASO_nt_ (Control ASO Non-targeting) 5’-CCTATAGGACTATCCAGGAA-3’; and ASO_Chchd10_ (Mouse Chchd10) 5’-AATAATTATGTCTCCTGT-3’. All ASOs were 17 to 20 nucleotides in length, comprised of 2’-*O*-methoxethyl (MOE) and/or constrained ethyl deoxyribose (cEt) modified nucleotides at each terminus flanking a central deoxynucleotide DNA gap. Internucleotide linkages are phosphorothioate interspersed with phosphodiester, and all cytosine residues are 5’-methylcytosines. All ASOs were delivered in newborn mice (at P0) under isoflurane anesthesia by injection in the right lateral ventricle of the brain. 2μl of ASO at 10μg/μl concentration in a sterile PBS solution with an additional 3μl of a vital dye (Fast Green, Sigma) were co-injected (total volume injected 5μl) in each mouse.

### Human post-mortem tissue

The human post-mortem tissue was obtained 5–24 hours after death (Table S1). Human post-mortem brain (frozen motor cortex for WB analysis) and spinal cord sections (Formalin fixed paraffin embedded or FFPE for immunohistochemistry and confocal microscopy analysis; N= 5; SOD1 fALS) were obtained from the archives of New York Brain Bank of Columbia University with consent obtained from the patient’s next of kin. Age matched controls (N=3) both frozen tissue and FFPE tissue sections were obtained from the Department of Neuropathology, Amsterdam UMC. Autopsy tissue were obtained according to New York State law and the guidelines of the Department of Pathology of Columbia University and New York Presbyterian Hospital as well as the guidelines of Department of Neuropathology, Amsterdam UMC. In the State of New York, research involving autopsy material does not meet the regulatory definition of ‘human subject research’ and is not subject to institutional review board oversight. The controls included in the present study were adult individuals without any history of neurological disease based on their last clinical evaluation. The demographic details of all the SOD1-fALS patients and the normal non-neurological controls included in this study are summarized in Table 1.

#### Immunofluorescence

Double immunofluorescence staining was performed as described elsewhere (Motaln et al., 2023). Briefly, deparaffinized tissue sections were heated in citrate buffer (pH 6, DAKO) for 20 minutes in a pressure cooker for antigen retrieval. Sections were then blocked with ready-to-use 10% normal goat serum (Life Technologies, MD, USA) for 1 hour at room temperature to avoid non-specific binding. They were then incubated with VAChT antibody (Synaptic Systems, cat.no-139308) and CHCHD10 antibody (Millipore -MABN1524) 1;200 dilution overnight at 4°C. After a 10-minute wash in TBS-T for 3 times, the sections were incubated with an Alexa-conjugated secondary antibody (1:500 in TBS-T) at room temperature for 2 hours. Sections were then washed in TBS-T (2 x 10 minutes) and stained for 10 minutes with 0.1% Sudan Black in 80% ethanol to suppress endogenous lipofuscin autofluorescence. Finally, the sections were washed for 5 minutes in TBS-T and mounted with Vectashield mounting medium (Vector Laboratories) containing DAPI.

#### Western blot of human motor cortex post-mortem tissue

For immunoblot analysis performed on post-mortem tissue, frozen motor cortex tissue (control; N=3, SOD1-FALS; N=5) were weighed (∼60-80 mg/sample), resuspended in Triton X lysis buffer, and incubated on ice for 30 min followed by sonication. Clear lysates were obtained after centrifugation for 5 min at 2500 x g and protein concentrations were determined using the BCA method (Molecular Probes). Equal amounts of protein were boiled for 5 min in 1X SDS sample buffer (Bio-rad) and subjected to 10 SDS-PAGE electrophoresis at 20mA/gel before being transferred to a nitrocellulose membrane. Transfer lasted 1 hour and 30 minutes at 350 mA and was followed by blocking in 4% skimmed milk in 0.08% Tween 20/Tris-buffered saline (TBS-T) for 30 min before incubation with primary antibodies Chchd10 antibodies, either: i) mouse Ab; Millipore -MABN1524, 1;2000 dilution or ii) rabbit Ab; Proteintech, Cat #: 25671-1-AP, Dilution 1:5000; GAPDH antibody (mouse Ab, Proteintech, Cat #: 60004-1-Ig, Dilution 1:10000) overnight at 4°C. After incubating the primary antibody overnight at 4°C under gently shaking, membranes were washed three times with TBS-T for 10 minutes each and incubated with the appropriate horseradish peroxidase-conjugated secondary antibody for 1 h (antibody dilution 1:10,000) followed by the same washing procedure. Immunoreactive proteins were detected by enhanced chemiluminescence (Bio-Rad). Densitometric quantification of the band intensity was normalized to GAPDH levels using Adobe Photoshop CS5.

#### Statistical Analysis

Results are expressed as mean + standard error of the mean (sem) from at least three independent experiments using three or more animals/patients per experimental group unless differently indicated in the figure legend. Shapiro-Wilk normality test was used to test for symmetric data distribution. For comparison of two groups: For a parametric distribution of two groups an unpaired t-test or multiple t test was used when standard error of the mean of both populations were the same. Mann-Whitney or multiple Mann-Whitney test was used for nonparametric distribution. For comparison of three groups: A one-way ANOVA with Tukey multiple comparison tests was applied for a parametric distribution of three groups. “n” values indicate number of motor neurons analyzed, and “N” indicate the number of animals/patients, as indicated in the figure legend. Statistical comparison was performed only across averaged animals or patients and not by individual values from motor neurons. GraphPad Prism 10 was used for all statistical analyses, and p values are indicated in the figure/figure legend.

#### Ethical Approval

All procedures involving the use of post-mortem tissue samples, were performed under the ethical standards of the institutional and/or national research committee as well as with the 1964 Helsinki Declaration and its later amendments. In the State of New York, research involving autopsy material does not meet the regulatory definition of ‘human subject research’ and is not subject to institutional review board oversight.

## Acknowledgement

We would like to thank Drs Livio Pellizzoni and Emily Lowry for providing feedback on the manuscript.

This work has been funded by Project ALS (GZM).

## Data Availability

All data produced in the present study are available upon reasonable request to the corresponding author.

## SUPPLEMENTAL FIGURE LEGENDS

**Supplementary Figure 1. A**b**sence of pathology in SOD1-G93A male mice at P30.** (**A**) Time framework for morphological and physiological assays. Note that CTb injection was performed ∼1week prior to terminal experiment. (**B**) Frequency distribution of motor neuron soma size from P50 control mice (L4-L5 spinal segment). The values shown in the inset for γ-motor neurons and for α-motor neurons is the average ± SEM. (**C**) Z-stack projection confocal images showing ChAT immunoreactivity (red) and labelled TA motor neurons with CTb-488 (green) for a control and a mutant male mouse at P30. Merged images are shown on the right. D: dorsal, V: ventral, M: medial, L: lateral. (**D**) Number of TA α-motor neurons in control (N=6) and SOD1-G93A mutant male mice (N=6) at P30. There was no significant difference (p=0.88); t-test. (**E**) Diagram illustrating the experimental protocol for *in vivo* tension recordings from the TA muscle following stimulation of the common peroneal (CP) nerve. The tendon of the TA muscle was mounted on a force transducer to measure the force produced by the TA muscle. A bipolar electrode inserted in the belly of the muscle was used to record EMG activity. All other surrounding muscles were denervated. (**F**) Superimposed tension recordings from the TA muscle following incremental stimulation intensity of the CP nerve, revealing the total number of motor units recruited sequentially in a control (black) and a mutant (red) mouse at P30. (**G**) The number of functional TA motor units in control (black) and mutant (red) mice at P30. There was no significant difference (p=0.96); t-test. The same mice were used for the results shown in (C). (**H**) Tension recordings showing the maximum force produced by the TA muscle, in response to supramaximal stimulation of the CP nerve at 125Hz (for 2secs) in control (black) and mutant (red) mice at P30. (**I**) Maximum force in control (black; N=4) and mutant (red, N=5) mice at P30. There was no significant difference (p=0.82); t-test. (**J**) EMG recordings of a compound muscle action potential (CMAP) from the TA muscle following supramaximal intensity stimulation (yellow) of the CP nerve in a control (black) and a mutant (red) mouse at P30. (**K**) CMAP amplitude (measured peak-to-peak) in control (black; N=4) and mutant (red, N=4) mice at P30. No significance, p=0.11, t-test. (**L**) Z-stack projection of confocal images showing immunoreactivity of α-BTX (red), marking the post-synaptic site, and synaptophysin (green), marking the pre-synaptic site of neuromuscular junction (NMJ) synapses in the TA muscle from a mutant mouse at P30. Dotted boxes show at higher magnification a single innervated NMJ synapse, evident by the colocalization of the pre- and post-synaptic markers. (**M**) The number of NMJ synapses in mutant mice at P30 that were innervated (N=3 mice). All graphs show mean ± SEM.

**Supplementary Figure 2. P**r**edominant loss of FF type motor units in SOD1-G93A male mice.** (**A**) Z-stack projection confocal images of ChAT (red), MMP-9 (blue) immunoreactivity and CTb-488 (green) retrograde labelling of TA motor neurons in a control and mutant mouse at P50. (**B**) Average number of TA Fast motor neurons in control (black, N=3) and mutant (red, N=3) male mice at P50. (**C**) Frequency distribution of individual TA motor unit twitch force in control (black, N=3) and mutant (red, N=3) cohort at P50.

**Supplementary Figure 3. M**o**tor unit dysfunction in SOD1 mice at P50.** (**A**) CMAP values at different time points examined during the fatigue test in control (black, N=3 mice) and SOD1 mice (red, N=3) at P50. * p<0.01. (**B**) Traces of fused muscle force at various time points (shown in seconds) during the fatigue test in control (top row) and SOD1 mice (bottom row) at P50. (**C**) Maximum fused muscle force at various time points during the fatigue test in control (N=3 mice) and SOD1 mice (N=3) at P50. (**D**) Z-stack projection confocal images showing α-BTX (red) and Synaptophysin (green) immunoreactivity in NMJ synapses from TA muscles in a control mouse at P50. (**E**) Immunoreactivity against muscle fiber types IIb (red), IIa (blue) and laminin (white) in a control and SOD1 TA muscle. (**F**) Immunoreactivity from an adjoining cryostat section to that shown in (E) for IIx (yellow), IIa (blue) and laminin (white) in a control (top row) and a SOD1 (bottom row) TA muscle.

**Supplementary Figure 4. L**a**ser capture microdissection (LCM), validation of Chcdh10 antibody and Chchd2 immunoreactivity, no variability across human postmortem motor neurons and significant increase of Chchd10 with a different Chchd10 antibody in postmortem ALS cortices.** (**A_1,2_**) Epifluorescent images showing labeled TA motor neurons with CTb-555 (A_1_) and during laser capture microdissection (LCM) (A_2_). Arrow points to the laser cutting the tissue around the circumference of the motor neurons drawn manually. (**B_1,2_**) Epifluorescent images showing individual motor neurons collected in a vial following successful laser microdissection (B_1_). Box in yellow is shown at a higher magnification on the right (B_2_). (**C**) Validation of the specificity of the Chchd10 antibody immunoreactivity. No signal was observed in a Chcdh10 knockout tissue. A robust signal was observed in a spinal cord from a wild type. (**D**) Optical intensity measurements (in Arbitrary Units) of ChAT immunoreactivity from three controls and three SOD1-G93A mice from L4-L5 motor neurons at P50 (n=20 motor neurons/mouse). ns: no significance, OneWay ANOVA, Tukey’s *post hoc* test. (**E**) Chchd10 optical intensity normalized to VAChT optical signal, expressed in arbitrary units (AU) from individual motor neurons in three different spinal cords from postmortem of non-neurological subjects. (**F**) Similar to (E) but for motor neurons from four postmortem SOD1 ALS patient spinal cords. ns: not significant, OneWay ANOVA, Tukey’s *post hoc* test. (**G**) Western blot for GAPDH (top) and Chchd10 (bottom; cut gel) with a different Chchd10 antibody used for the results shown in Fig.4. (**H**) Significant increase in Chchd10 protein in SOD1 cortices compared to controls. * p=0.0215, unpaired t-test.

**Supplementary Figure 5. L**o**w variability in Chchd10 expression in motor neurons within the same mouse experimental group.** The ratio of Chchd10 over ChAT optical intensity signals reveal no significant differences for motor neurons analyzed across mice within the same experimental group. Control mice in grey, SOD1-G93A mice in red and SOD1 mice treated with ASO_Chchd10_ in pink (the number in each bar shows the number of motor neurons analyzed). ns: not significant, ANOVA, with Tukey’s *post hoc* test.

**Supplementary Figure 6. T**r**eatment with ASO_Chchd10_ restores fatigable motor units of SOD1 mice.** (**A**) Fused tetanic force in the TA muscle following supramaximal stimulation of the CP nerve at 125Hz in a control (black), SOD1 (red), SOD1+ASO_nt_ (purple), SOD1+ASO_Chchd10_ (pink) and a SOD1+ASO_hSOD1_ (orange) mouse at P50. (**B,C**) Maximum twitch force for all seven experimental groups at P50 for a single twitch (B) or tetanic (C) stimulation (125Hz). *** p<0.001, OneWay ANOVA, Tukey’s *post hoc* test. Data points are from individual mice; Control (N=6 mice), Control+ASO_nt_ (N=4), Control+ASO_Chchd10_ (N=4), SOD1 (N=5), SOD1+ASO_nt_ (N=3), SOD1+ASO_Chchd10_ (N=4), SOD1+ASO_hSOD1_ (N=4). (**D,E**) CMAP responses from TA muscle during fatigue test in a SOD1+ASO_Chchd10_ (D, pink) and a SOD1+ASO_hSOD1_ (E, orange) mouse at P50. First (1^st^ second, colored) and last (180^th^ second, black) are shown for both mice. (**F**) Change of CMAP amplitude during high frequency (125Hz) for 2 seconds in all seven experimental groups. Maximal force (**G**) and CMAP amplitude (**H**) change during the fatigue test for 3 minutes in all experimental groups at P50. Control (N=4 mice), Control+ASO_nt_ (N=3), Control+ASO_Chchd10_ (N=4), SOD1 (N=4), SOD1+ASO_nt_ (N=3), SOD1+ASO_Chchd10_ (N=4), SOD1+ASO_hSOD1_ (N=4).

## REFERENCES

Ajroud-Driss, S., Fecto, F., Ajroud, K., Lalani, I., Calvo, S. E., Mootha, V. K., Deng, H. X., Siddique, N., Tahmoush, A. J., Heiman-Patterson, T. D., & Siddique, T. (2015). Mutation in the novel nuclear-encoded mitochondrial protein CHCHD10 in a family with autosomal dominant mitochondrial myopathy. Neurogenetics, 16(1), 1–9. 10.1007/s10048-014-0421-1

Alves, C. J., de Santana, L. P., dos Santos, A. J., de Oliveira, G. P., Duobles, T., Scorisa, J. M., Martins, R. S., Maximino, J. R., & Chadi, G. (2011). Early motor and electrophysiological changes in transgenic mouse model of amyotrophic lateral sclerosis and gender differences on clinical outcome. Brain Res, 1394, 90–104. 10.1016/j.brainres.2011.02.060

Anderson, C. J., Bredvik, K., Burstein, S. R., Davis, C., Meadows, S. M., Dash, J., Case, L., Milner, T. A., Kawamata, H., Zuberi, A., Piersigilli, A., Lutz, C., & Manfredi, G. (2019). ALS/FTD mutant CHCHD10 mice reveal a tissue-specific toxic gain-of-function and mitochondrial stress response. Acta Neuropathol, 138(1), 103–121. 10.1007/s00401-019-01989-y

Arai, T., Hasegawa, M., Akiyama, H., Ikeda, K., Nonaka, T., Mori, H., Mann, D., Tsuchiya, K., Yoshida, M., Hashizume, Y., & Oda, T. (2006). TDP-43 is a component of ubiquitin-positive tau-negative inclusions in frontotemporal lobar degeneration and amyotrophic lateral sclerosis. Biochem Biophys Res Commun, 351(3), 602–611. 10.1016/j.bbrc.2006.10.093

Baczyk, M., Krutki, P., & Zytnicki, D. (2021). Is there hope that transpinal direct current stimulation corrects motoneuron excitability and provides neuroprotection in amyotrophic lateral sclerosis? Physiol Rep, 9(2), e14706. 10.14814/phy2.14706

Bandyopadhyay, U., Cotney, J., Nagy, M., Oh, S., Leng, J., Mahajan, M., Mane, S., Fenton, W. A., Noonan, J. P., & Horwich, A. L. (2013). RNA-Seq profiling of spinal cord motor neurons from a presymptomatic SOD1 ALS mouse. PLoS One, 8(1), e53575. 10.1371/journal.pone.0053575

Bannwarth, S., Ait-El-Mkadem, S., Chaussenot, A., Genin, E. C., Lacas-Gervais, S., Fragaki, K., Berg-Alonso, L., Kageyama, Y., Serre, V., Moore, D. G., Verschueren, A., Rouzier, C., Le Ber, I., Augé, G., Cochaud, C., Lespinasse, F., N’Guyen, K., de Septenville, A., Brice, A.,…Paquis-Flucklinger, V. (2014). A mitochondrial origin for frontotemporal dementia and amyotrophic lateral sclerosis through CHCHD10 involvement. Brain, 137(Pt 8), 2329–2345. 10.1093/brain/awu138

Bennett, E. J., Mead, R. J., Azzouz, M., Shaw, P. J., & Grierson, A. J. (2014). Early detection of motor dysfunction in the SOD1G93A mouse model of Amyotrophic Lateral Sclerosis (ALS) using home cage running wheels. PLoS One, 9(9), e107918. 10.1371/journal.pone.0107918

Burstein, S. R., Valsecchi, F., Kawamata, H., Bourens, M., Zeng, R., Zuberi, A., Milner, T. A., Cloonan, S. M., Lutz, C., Barrientos, A., & Manfredi, G. (2018). In vitro and in vivo studies of the ALS-FTLD protein CHCHD10 reveal novel mitochondrial topology and protein interactions. Hum Mol Genet, 27(1), 160–177. 10.1093/hmg/ddx397

Choi, C. I., Lee, Y. D., Gwag, B. J., Cho, S. I., Kim, S. S., & Suh-Kim, H. (2008). Effects of estrogen on lifespan and motor functions in female hSOD1 G93A transgenic mice. J Neurol Sci, 268(1-2), 40–47. 10.1016/j.jns.2007.10.024

Du, P., Kibbe, W. A., & Lin, S. M. (2008). lumi: a pipeline for processing Illumina microarray. Bioinformatics, 24(13), 1547–1548. 10.1093/bioinformatics/btn224

Ferraiuolo, L., Heath, P. R., Holden, H., Kasher, P., Kirby, J., & Shaw, P. J. (2007). Microarray analysis of the cellular pathways involved in the adaptation to and progression of motor neuron injury in the SOD1 G93A mouse model of familial ALS. J Neurosci, 27(34), 9201–9219. 10.1523/jneurosci.1470-07.2007

Fletcher, E. V., Simon, C. M., Pagiazitis, J. G., Chalif, J. I., Vukojicic, A., Drobac, E., Wang, X., & Mentis, G. Z. (2017). Reduced sensory synaptic excitation impairs motor neuron function via Kv2.1 in spinal muscular atrophy. Nat Neurosci, 20(7), 905–916.10.1038/nn.4561

Friese, A., Kaltschmidt, J. A., Ladle, D. R., Sigrist, M., Jessell, T. M., & Arber, S. (2009). Gamma and alpha motor neurons distinguished by expression of transcription factor Err3. Proc Natl Acad Sci U S A, 106(32), 13588–13593. 10.1073/pnas.0906809106

Genin, E. C., Bannwarth, S., Ropert, B., Lespinasse, F., Mauri-Crouzet, A., Augé, G., Fragaki, K., Cochaud, C., Donnarumma, E., Lacas-Gervais, S., Wai, T., & Paquis-Flucklinger, V. (2022). CHCHD10 and SLP2 control the stability of the PHB complex: a key factor for motor neuron viability. Brain, 145(10), 3415–3430. 10.1093/brain/awac197

Genin, E. C., Madji Hounoum, B., Bannwarth, S., Fragaki, K., Lacas-Gervais, S., Mauri-Crouzet, A., Lespinasse, F., Neveu, J., Ropert, B., Augé, G., Cochaud, C., Lefebvre-Omar, C., Bigou, S., Chiot, A., Mochel, F., Boillée, S., Lobsiger, C. S., Bohl, D., Ricci, J. E., & Paquis-Flucklinger, V. (2019). Mitochondrial defect in muscle precedes neuromuscular junction degeneration and motor neuron death in CHCHD10(S59L/+) mouse. Acta Neuropathol, 138(1), 123–145. 10.1007/s00401-019-01988-z

Genin, E. C., Plutino, M., Bannwarth, S., Villa, E., Cisneros-Barroso, E., Roy, M., Ortega-Vila, B., Fragaki, K., Lespinasse, F., Pinero-Martos, E., Augé, G., Moore, D., Burté, F., Lacas-Gervais, S., Kageyama, Y., Itoh, K., Yu-Wai-Man, P., Sesaki, H., Ricci, J. E.,…Paquis-Flucklinger, V. (2016). CHCHD10 mutations promote loss of mitochondrial cristae junctions with impaired mitochondrial genome maintenance and inhibition of apoptosis. EMBO Mol Med, 8(1), 58–72. 10.15252/emmm.201505496

Goutman, S. A., Hardiman, O., Al-Chalabi, A., Chió, A., Savelieff, M. G., Kiernan, M. C., & Feldman, E. L. (2022). Emerging insights into the complex genetics and pathophysiology of amyotrophic lateral sclerosis. Lancet Neurol, 21(5), 465–479. 10.1016/s1474-4422(21)00414-2

Gurney, M. E., Pu, H., Chiu, A. Y., Dal Canto, M. C., Polchow, C. Y., Alexander, D. D., Caliendo, J., Hentati, A., Kwon, Y. W., Deng, H. X., & et al. (1994). Motor neuron degeneration in mice that express a human Cu,Zn superoxide dismutase mutation. Science, 264(5166), 1772–1775. 10.1126/science.8209258

Hadzipasic, M., Ni, W., Nagy, M., Steenrod, N., McGinley, M. J., Kaushal, A., Thomas, E., McCormick, D. A., & Horwich, A. L. (2016). Reduced high-frequency motor neuron firing, EMG fractionation, and gait variability in awake walking ALS mice. Proc Natl Acad Sci U S A, 113(47), E7600– e7609. 10.1073/pnas.1616832113

Hegedus, J., Putman, C. T., & Gordon, T. (2007). Time course of preferential motor unit loss in the SOD1 G93A mouse model of amyotrophic lateral sclerosis. Neurobiol Dis, 28(2), 154–164. 10.1016/j.nbd.2007.07.003

Hegedus, J., Putman, C. T., Tyreman, N., & Gordon, T. (2008). Preferential motor unit loss in the SOD1 G93A transgenic mouse model of amyotrophic lateral sclerosis. J Physiol, 586(14), 3337–3351. 10.1113/jphysiol.2007.149286

Herbison, G. J., Jaweed, M. M., & Ditunno, J. F. (1982). Muscle fiber types. Arch Phys Med Rehabil, 63(5), 227–230.

Huang, M., Liu, Y. U., Yao, X., Qin, D., & Su, H. (2024). Variability in SOD1-associated amyotrophic lateral sclerosis: geographic patterns, clinical heterogeneity, molecular alterations, and therapeutic implications. Transl Neurodegener, 13(1), 28. 10.1186/s40035-024-00416-x

Ito, Y., Yamada, M., Tanaka, H., Aida, K., Tsuruma, K., Shimazawa, M., Hozumi, I., Inuzuka, T., Takahashi, H., & Hara, H. (2009). Involvement of CHOP, an ER-stress apoptotic mediator, in both human sporadic ALS and ALS model mice. Neurobiol Dis, 36(3), 470–476. 10.1016/j.nbd.2009.08.013

Kaplan, A., Spiller, K. J., Towne, C., Kanning, K. C., Choe, G. T., Geber, A., Akay, T., Aebischer, P., & Henderson, C. E. (2014). Neuronal matrix metalloproteinase-9 is a determinant of selective neurodegeneration. Neuron, 81(2), 333–348. 10.1016/j.neuron.2013.12.009

Kurzwelly, D., Krüger, S., Biskup, S., & Heneka, M. T. (2015). A distinct clinical phenotype in a German kindred with motor neuron disease carrying a CHCHD10 mutation. Brain, 138(Pt 9), e376. 10.1093/brain/awv014

Kwan, J. Y., Lantz, C. I., Korobeynikov, V. A., Snyder, A., Huang, X., Haselhuhn, T., Dore, K. N., Madruga, A., Danielian, L. E., Schindler, A. B., Chia, R., Rasheed, M., Crook, J., Szabo, M., Portley, M., Sherer, C. M., King, M. C., Huang, T. H., Kosa, P.,…Narendra, D. P. (2026). Clinical and biochemical characterization of amyotrophic lateral sclerosis in a CHCHD10 R15L family. Brain. 10.1093/brain/awag115

Lehmer, C., Schludi, M. H., Ransom, L., Greiling, J., Junghänel, M., Exner, N., Riemenschneider, H., van der Zee, J., Van Broeckhoven, C., Weydt, P., Heneka, M. T., & Edbauer, D. (2018). A novel CHCHD10 mutation implicates a Mia40-dependent mitochondrial import deficit in ALS. EMBO Mol Med, 10(6). 10.15252/emmm.201708558

Lin, S. M., Du, P., Huber, W., & Kibbe, W. A. (2008). Model-based variance-stabilizing transformation for Illumina microarray data. Nucleic Acids Res, 36(2), e11. 10.1093/nar/gkm1075

Liu, Y. T., Huang, X., Nguyen, D., Shammas, M. K., Wu, B. P., Dombi, E., Springer, D. A., Poulton, J., Sekine, S., & Narendra, D. P. (2020). Loss of CHCHD2 and CHCHD10 activates OMA1 peptidase to disrupt mitochondrial cristae phenocopying patient mutations. Hum Mol Genet, 29(9), 1547–1567. 10.1093/hmg/ddaa077

Lu, C. H., Petzold, A., Topping, J., Allen, K., Macdonald-Wallis, C., Clarke, J., Pearce, N., Kuhle, J., Giovannoni, G., Fratta, P., Sidle, K., Fish, M., Orrell, R., Howard, R., Greensmith, L., & Malaspina, A. (2015). Plasma neurofilament heavy chain levels and disease progression in amyotrophic lateral sclerosis: insights from a longitudinal study. J Neurol Neurosurg Psychiatry, 86(5), 565–573. 10.1136/jnnp-2014-307672

Lv, G., Sayles, N. M., Huang, Y., Mancinelli, C., McAvoy, K., Shneider, N. A., Manfredi, G., Kawamata, H., & Eliezer, D. (2025). Amyloid fibril structures link CHCHD10 and CHCHD2 to neurodegeneration. Nat Commun, 16(1), 7121. 10.1038/s41467-025-62149-3

Mackenzie, I. R., Bigio, E. H., Ince, P. G., Geser, F., Neumann, M., Cairns, N. J., Kwong, L. K., Forman, M. S., Ravits, J., Stewart, H., Eisen, A., McClusky, L., Kretzschmar, H. A., Monoranu, C. M., Highley, J. R., Kirby, J., Siddique, T., Shaw, P. J., Lee, V. M., & Trojanowski, J. Q. (2007). Pathological TDP-43 distinguishes sporadic amyotrophic lateral sclerosis from amyotrophic lateral sclerosis with SOD1 mutations. Ann Neurol, 61(5), 427–434. 10.1002/ana.21147

Mackenzie, I. R., Rademakers, R., & Neumann, M. (2010). TDP-43 and FUS in amyotrophic lateral sclerosis and frontotemporal dementia. Lancet Neurol, 9(10), 995–1007. 10.1016/s1474-4422(10)70195-2

Manuel, M., & Zytnicki, D. (2011). Alpha, beta and gamma motoneurons: functional diversity in the motor system’s final pathway. J Integr Neurosci, 10(3), 243–276. 10.1142/s0219635211002786

Martínez-Silva, M. L., Imhoff-Manuel, R. D., Sharma, A., Heckman, C. J., Shneider, N. A., Roselli, F., Zytnicki, D., & Manuel, M. (2018). Hypoexcitability precedes denervation in the large fast-contracting motor units in two unrelated mouse models of ALS. Elife, 7. 10.7554/eLife.30955

Masrori, P., & Van Damme, P. (2020). Amyotrophic lateral sclerosis: a clinical review. Eur J Neurol, 27(10), 1918–1929. 10.1111/ene.14393

McCampbell, A., Cole, T., Wegener, A. J., Tomassy, G. S., Setnicka, A., Farley, B. J., Schoch, K. M., Hoye, M. L., Shabsovich, M., Sun, L., Luo, Y., Zhang, M., Comfort, N., Wang, B., Amacker, J., Thankamony, S., Salzman, D. W., Cudkowicz, M., Graham, D. L.,…Miller, T. M. (2018). Antisense oligonucleotides extend survival and reverse decrement in muscle response in ALS models. J Clin Invest, 128(8), 3558–3567. 10.1172/jci99081

Mei, I., Nichterwitz, S., Leboeuf, M., Nijssen, J., Lenoel, I., Repsilber, D., Lobsiger, C. S., & Hedlund, E. (2025). Transcriptional modulation unique to vulnerable motor neurons predicts ALS across species and SOD1 mutations. Genome Res. 10.1101/gr.279501.124

Moens, T. G., Da Cruz, S., Neumann, M., Shelkovnikova, T. A., Shneider, N. A., & Van Den Bosch, L. (2025). Amyotrophic lateral sclerosis caused by FUS mutations: advances with broad implications. Lancet Neurol, 24(2), 166–178. 10.1016/s1474-4422(24)00517-9

Monteiro Neto, J. R., de Souza, G. F., Dos Santos, V. M., de Holanda Paranhos, L., Ribeiro, G. D., Magalhães, R. S. S., Queiroz, D. D., & Eleutherio, E. C. A. (2025). SOD1, A Crucial Protein for Neural Biochemistry: Dysfunction and Risk of Amyotrophic Lateral Sclerosis. Mol Neurobiol. 10.1007/s12035-025-05067-1

Moon, Y., Balke, J. E., Madorma, D., Siegel, M. P., Knowels, G., Brouckaert, P., Buys, E. S., Marcinek, D. J., & Percival, J. M. (2017). Nitric Oxide Regulates Skeletal Muscle Fatigue, Fiber Type, Microtubule Organization, and Mitochondrial ATP Synthesis Efficiency Through cGMP-Dependent Mechanisms. Antioxid Redox Signal, 26(17), 966–985. 10.1089/ars.2016.6630

Motaln, H., Cercek, U., Yamoah, A., Tripathi, P., Aronica, E., Goswami, A., & Rogelj, B. (2023). Abl kinase-mediated FUS Tyr526 phosphorylation alters nucleocytoplasmic FUS localization in FTLD-FUS. Brain, 146(10), 4088–4104. 10.1093/brain/awad130

Neumann, M., Sampathu, D. M., Kwong, L. K., Truax, A. C., Micsenyi, M. C., Chou, T. T., Bruce, J., Schuck, T., Grossman, M., Clark, C. M., McCluskey, L. F., Miller, B. L., Masliah, E., Mackenzie, I. R., Feldman, H., Feiden, W., Kretzschmar, H. A., Trojanowski, J. Q., & Lee, V. M. (2006). Ubiquitinated TDP-43 in frontotemporal lobar degeneration and amyotrophic lateral sclerosis. Science, 314(5796), 130–133. 10.1126/science.1134108

Park, J., Stepanova, A., Dash, J., Southwell, N., Zhao, D., Konrad, C., Tyagi, P., Kwan, J. Y., Shneider, N. A., Mentis, G. Z., Manfredi, G., & Kawamata, H. (2025). A mouse model of CHCHD10 p.R15L familial ALS presents mild, age-related motor neuron degeneration without protein instability or mitochondrial dysfunction. bioRxiv. 10.64898/2025.12.29.696888

Perrin, F. E., Boisset, G., Docquier, M., Schaad, O., Descombes, P., & Kato, A. C. (2005). No widespread induction of cell death genes occurs in pure motoneurons in an amyotrophic lateral sclerosis mouse model. Hum Mol Genet, 14(21), 3309–3320. 10.1093/hmg/ddi357

Pun, S., Santos, A. F., Saxena, S., Xu, L., & Caroni, P. (2006). Selective vulnerability and pruning of phasic motoneuron axons in motoneuron disease alleviated by CNTF. Nat Neurosci, 9(3), 408– 419. 10.1038/nn1653

Robinson, M. D., McCarthy, D. J., & Smyth, G. K. (2010). edgeR: a Bioconductor package for differential expression analysis of digital gene expression data. Bioinformatics, 26(1), 139–140. 10.1093/bioinformatics/btp616

Rosen, D. R., Siddique, T., Patterson, D., Figlewicz, D. A., Sapp, P., Hentati, A., Donaldson, D., Goto, J., O’Regan, J. P., Deng, H. X., & et al. (1993). Mutations in Cu/Zn superoxide dismutase gene are associated with familial amyotrophic lateral sclerosis. Nature, 362(6415), 59–62. 10.1038/362059a0

Ryan É, B., Yan, J., Miller, N., Dayanidhi, S., Ma, Y. C., Deng, H. X., & Siddique, T. (2021). Early death of ALS-linked CHCHD10-R15L transgenic mice with central nervous system, skeletal muscle, and cardiac pathology. iScience, 24(2), 102061. 10.1016/j.isci.2021.102061

Schiaffino, S., & Reggiani, C. (1994). Myosin isoforms in mammalian skeletal muscle. J Appl Physiol (1985), *77*(2), 493–501. 10.1152/jappl.1994.77.2.493

Shammas, M. K., Huang, T. H., & Narendra, D. P. (2023). CHCHD2 and CHCHD10-related neurodegeneration: molecular pathogenesis and the path to precision therapy. Biochem Soc Trans, 51(2), 797–809. 10.1042/bst20221365

Shneider, N. A., Brown, M. N., Smith, C. A., Pickel, J., & Alvarez, F. J. (2009). Gamma motor neurons express distinct genetic markers at birth and require muscle spindle-derived GDNF for postnatal survival. Neural Dev, 4, 42. 10.1186/1749-8104-4-42

Simon, C. M., Dai, Y., Van Alstyne, M., Koutsioumpa, C., Pagiazitis, J. G., Chalif, J. I., Wang, X., Rabinowitz, J. E., Henderson, C. E., Pellizzoni, L., & Mentis, G. Z. (2017). Converging Mechanisms of p53 Activation Drive Motor Neuron Degeneration in Spinal Muscular Atrophy. Cell Rep, 21(13), 3767–3780. 10.1016/j.celrep.2017.12.003

Straub, I. R., Janer, A., Weraarpachai, W., Zinman, L., Robertson, J., Rogaeva, E., & Shoubridge, E. A. (2018). Loss of CHCHD10-CHCHD2 complexes required for respiration underlies the pathogenicity of a CHCHD10 mutation in ALS. Hum Mol Genet, 27(1), 178–189. 10.1093/hmg/ddx393

Sun, S., Sun, Y., Ling, S. C., Ferraiuolo, L., McAlonis-Downes, M., Zou, Y., Drenner, K., Wang, Y., Ditsworth, D., Tokunaga, S., Kopelevich, A., Kaspar, B. K., Lagier-Tourenne, C., & Cleveland, D. W. (2015). Translational profiling identifies a cascade of damage initiated in motor neurons and spreading to glia in mutant SOD1-mediated ALS. Proc Natl Acad Sci U S A, 112(50), E6993–7002. 10.1073/pnas.1520639112

Suzuki, M., Tork, C., Shelley, B., McHugh, J., Wallace, K., Klein, S. M., Lindstrom, M. J., & Svendsen, C. N. (2007). Sexual dimorphism in disease onset and progression of a rat model of ALS. Amyotroph Lateral Scler, 8(1), 20–25. 10.1080/17482960600982447

Tan, C. F., Eguchi, H., Tagawa, A., Onodera, O., Iwasaki, T., Tsujino, A., Nishizawa, M., Kakita, A., & Takahashi, H. (2007). TDP-43 immunoreactivity in neuronal inclusions in familial amyotrophic lateral sclerosis with or without SOD1 gene mutation. Acta Neuropathol, 113(5), 535–542. 10.1007/s00401-007-0206-9

Veldink, J. H., Bär, P. R., Joosten, E. A., Otten, M., Wokke, J. H., & van den Berg, L. H. (2003). Sexual differences in onset of disease and response to exercise in a transgenic model of ALS. Neuromuscul Disord, 13(9), 737–743. 10.1016/s0960-8966(03)00104-4

Verde, F., Otto, M., & Silani, V. (2021). Neurofilament Light Chain as Biomarker for Amyotrophic Lateral Sclerosis and Frontotemporal Dementia. Front Neurosci, 15, 679199. 10.3389/fnins.2021.679199

Whalen, R. G., Sell, S. M., Butler-Browne, G. S., Schwartz, K., Bouveret, P., & Pinset-Härstöm, I. (1981). Three myosin heavy-chain isozymes appear sequentially in rat muscle development. Nature, 292(5826), 805–809. 10.1038/292805a0

Workman, C., Jensen, L. J., Jarmer, H., Berka, R., Gautier, L., Nielser, H. B., Saxild, H. H., Nielsen, C., Brunak, S., & Knudsen, S. (2002). A new non-linear normalization method for reducing variability in DNA microarray experiments. Genome Biol, 3(9), research0048. 10.1186/gb-2002-3-9-research0048

Zhou, W., Ma, D., Sun, A. X., Tran, H. D., Ma, D. L., Singh, B. K., Zhou, J., Zhang, J., Wang, D., Zhao, Y., Yen, P. M., Goh, E., & Tan, E. K. (2019). PD-linked CHCHD2 mutations impair CHCHD10 and MICOS complex leading to mitochondria dysfunction. Hum Mol Genet, 28(7), 1100–1116. 10.1093/hmg/ddy413

Ziser, L., van Eijk, R. P. A., Kiernan, M. C., McRae, A., Henderson, R. D., Schultz, D., Needham, M., Mathers, S., McCombe, P., Talman, P., & Vucic, S. (2025). Amyotrophic lateral sclerosis established as a multistep process across phenotypes. Eur J Neurol, 32(1), e16532. 10.1111/ene.16532

