## Supplementary figures and images for "CHCHD10 upregulation drives motor neuron degeneration in SOD1-ALS through a shared disease pathway"

### Supplemental Fig 1

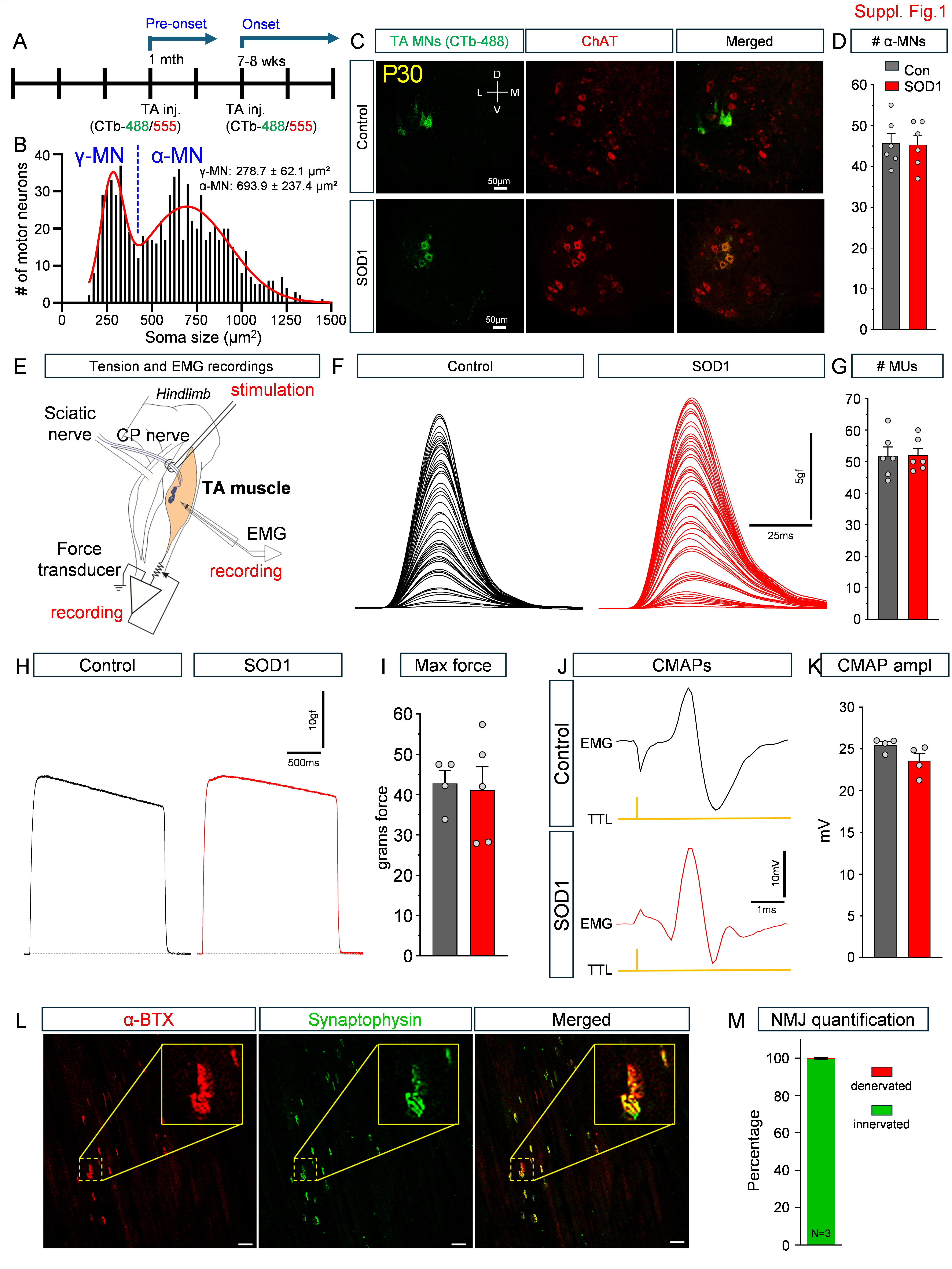

### Supplemental Fig 2

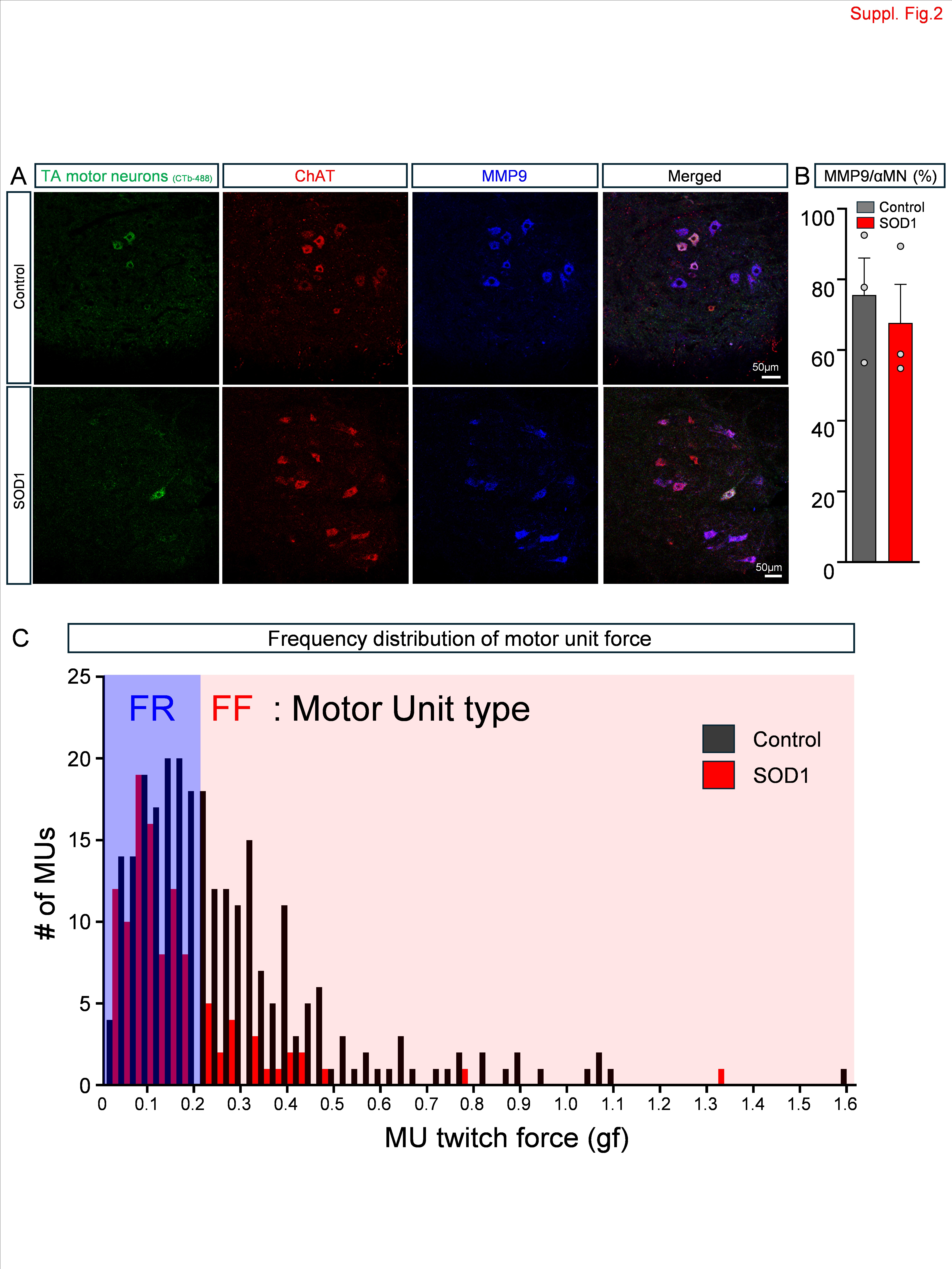

### Supplemental Fig 3

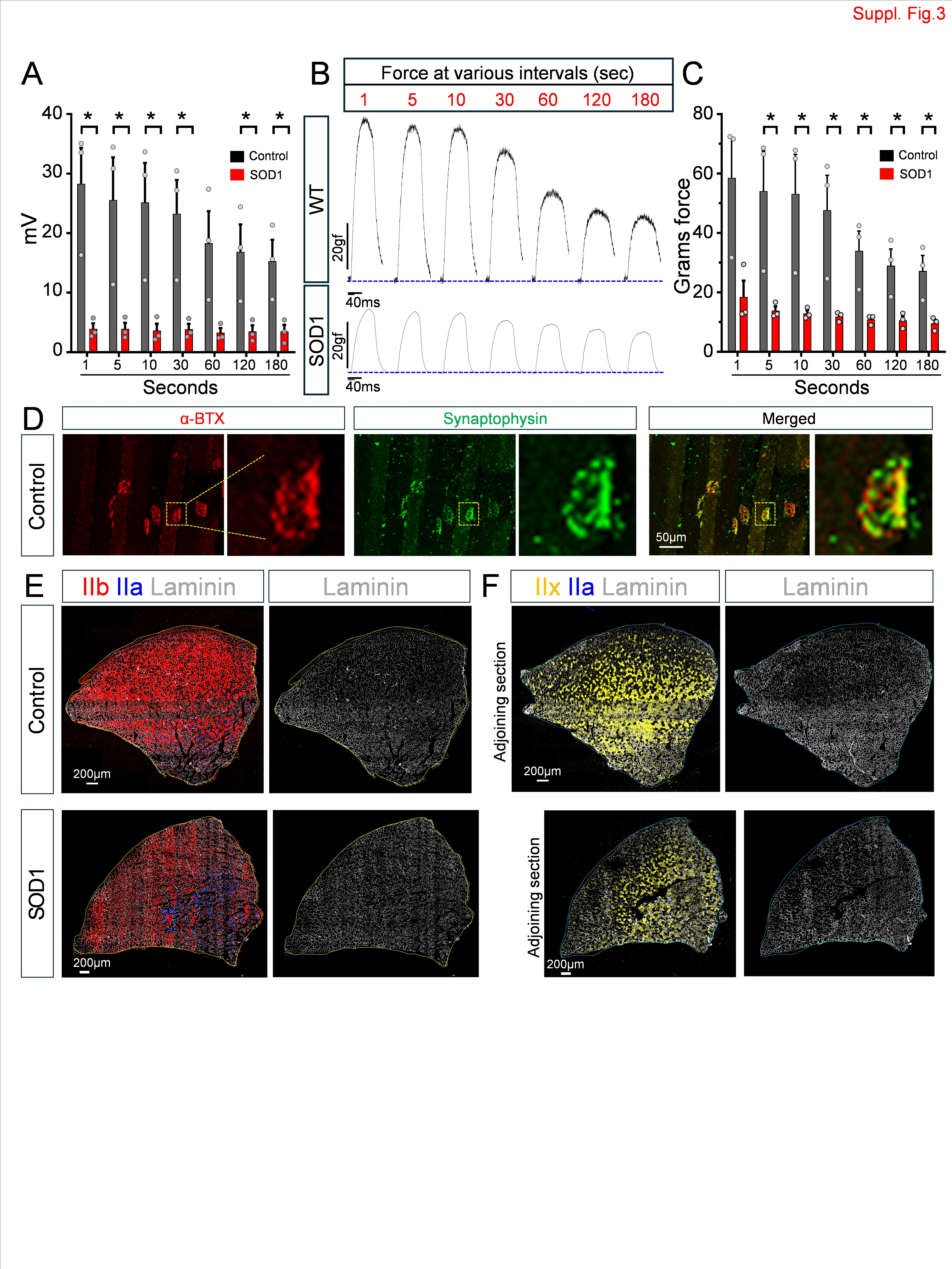

### Supplemental Fig 4

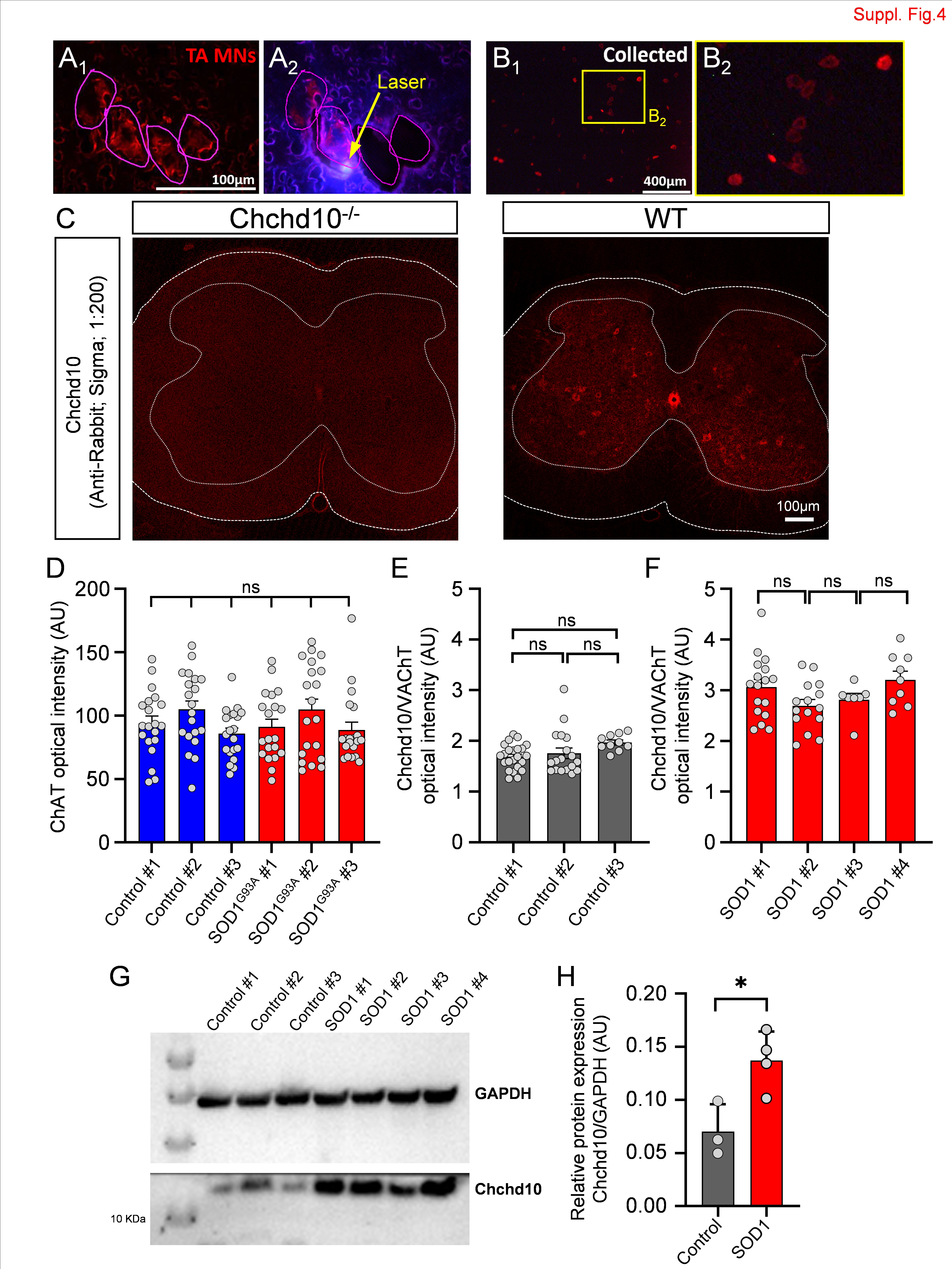

### Supplemental Fig 5

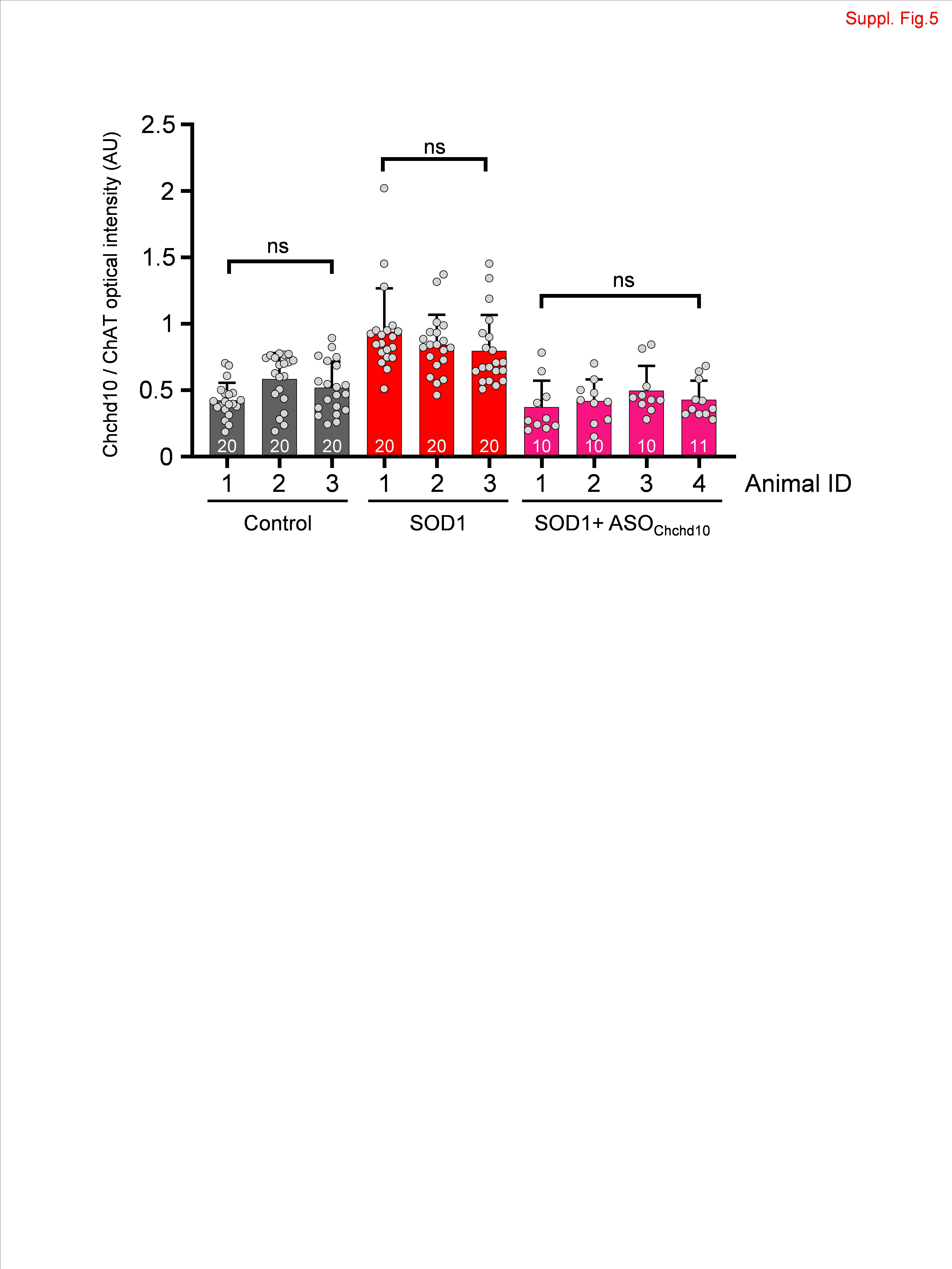

### Supplemental Fig 6

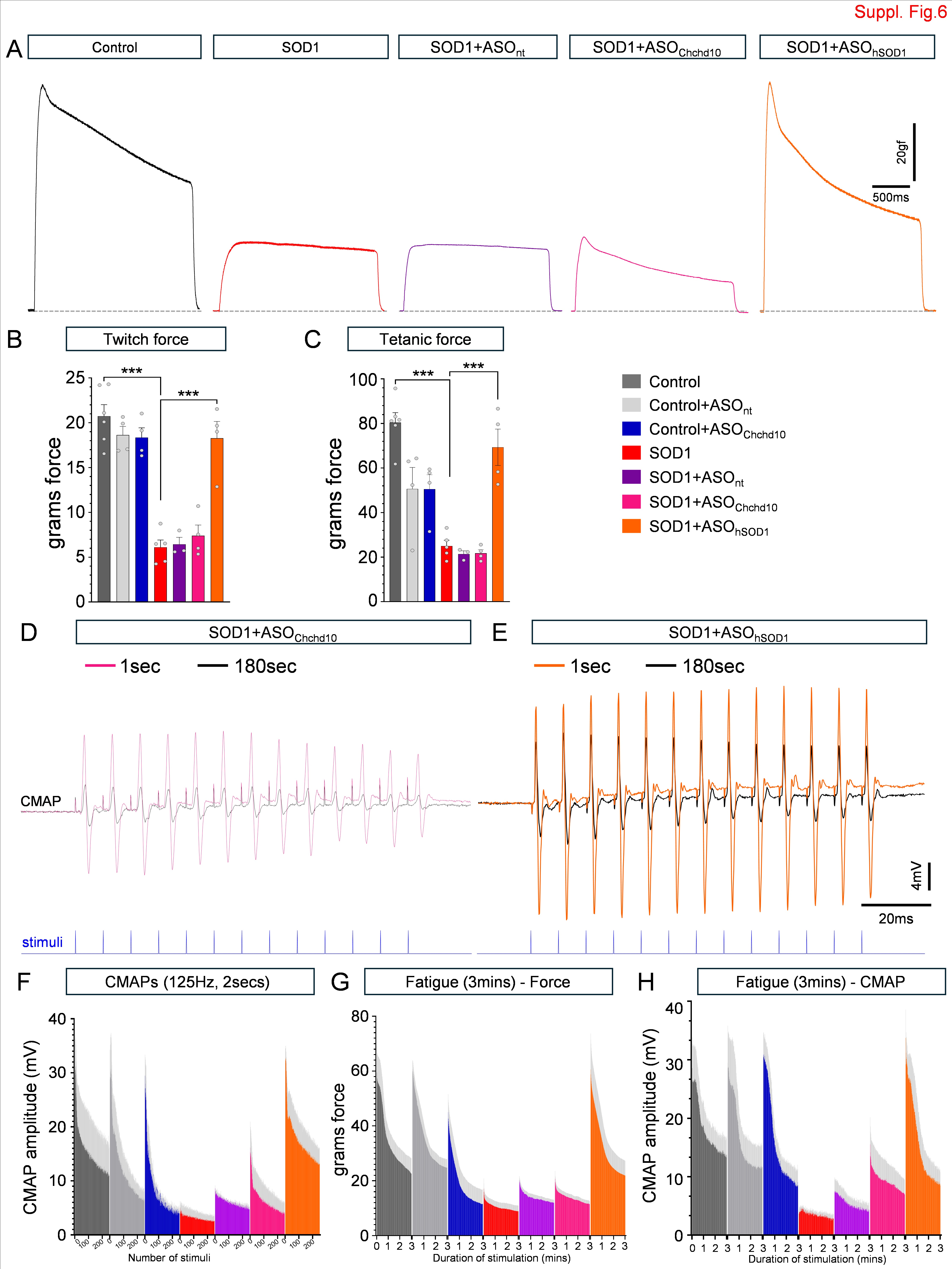
